# Mathematical Modelling of Combination Therapy Using Antiangiogenic Agents and Liposomal Chemotherapeutics

**DOI:** 10.64898/2026.12.04.26369684

**Authors:** Gavin Scott, Wenbo Zhan

## Abstract

The combination of antiangiogenic therapy and liposomal chemotherapy is a promising strategy for enhancing anticancer efficacy by exploiting vascular normalisation to improve tumour perfusion and drug delivery, while liposomal formulations optimise the pharmacokinetics of cytotoxic agents. However, the complex interplay between therapeutic agents and the tumour microenvironment remains incompletely understood. This study employs a mechanistic model to investigate the coupled dynamics of antiangiogenic and liposomal chemotherapeutic drug delivery, oxygen transport, microvascular remodelling, and tumour growth. Simulations show that combination therapy improves tumour oxygenation and tumour-cell killing relative to either monotherapy. The model reveals both synergistic and competing interactions among the underlying mechanisms. Chemotherapy-induced tumour-cell depletion suppresses tumour-driven angiogenesis, facilitating further vascular normalisation through intrinsic vascular regression and antiangiogenic treatment. The resulting improvement in vascular function enhances drug delivery, establishing a positive therapeutic feedback loop. In contrast, although vascular normalisation promotes drug transport from systemic circulation to the tumour, this benefit is counteracted by the accompanying reduction in tumour vascular volume. Similarly, improved tumour oxygenation stimulates tumour-cell proliferation, partially offsetting chemotherapy-induced cell killing. Consequently, tumour progression is governed by the dynamic interplay of underlying mechanisms. Parametric studies further identify tumour-localised payload release as the optimal delivery strategy. Under this strategy, increasing the drug-release rate, reducing liposomal plasma clearance, and enhancing vascular permeability improve therapeutic efficacy, although with diminishing returns and only within specific parameter ranges. These findings provide mechanistic insights into the combination therapy and highlight key design principles for improving anticancer efficacy.

## 1. Introduction

The microvasculature in solid tumours is typically characterised by abnormal morphology and function, including excessive vascular permeability, irregular vessel architecture, and heterogeneous blood perfusion (1). These abnormalities impede the delivery of oxygen and therapeutic agents to tumour tissues, leading to hypoxia and compromised treatment efficacy (2). Consequently, overcoming transport barriers within the tumour microenvironment remains a major challenge for improving cancer therapy. Liposomal formulations have been extensively developed to enhance the therapeutic performance of chemotherapeutic agents. Encapsulation of cytotoxic drugs within liposomes prolongs systemic circulation, reduces off-target toxicity, and promotes tumour accumulation through the enhanced permeability and retention effect. Several liposomal chemotherapeutic formulations have demonstrated clinical benefits in the treatment of solid tumours (3). However, despite their improved pharmacokinetic properties, the efficacy of liposomal chemotherapy remains strongly dependent on the tumour microenvironment. Poor vascular perfusion can significantly limit liposome transport and the subsequent accumulation of released drug within tumour tissues.

Antiangiogenic therapy has emerged as an important strategy for modulating the tumour vasculature (4). By targeting vascular endothelial growth factor-related signalling pathways, antiangiogenic agents can suppress pathological angiogenesis and alter vascular structure and function. Although excessive vessel pruning may reduce microvascular density, appropriately dosed antiangiogenic treatment can induce vascular normalisation, resulting in improved vascular function, enhanced blood perfusion, and increased oxygen supply. These changes have the potential to provide a transient therapeutic window during which drug delivery and treatment efficacy are improved. Therefore, the combination of antiangiogenic therapy and chemotherapy has attracted considerable attention as a promising strategy for enhancing therapeutic outcomes in solid tumours (5). Despite substantial experimental and clinical investigations, the mechanisms governing these coupled processes remain incompletely understood. In particular, quantitative analysis of the interactions among antiangiogenic treatment, vascular remodelling, oxygen transport, drug delivery, and tumour response is challenging to achieve experimentally.

The combination of antiangiogenic therapy and chemotherapy involves complex interactions between drugs and the tumour microenvironment. In vivo experiments often provide limited control over tumour physiological conditions, making it difficult to obtain reproducible and systematically comparable datasets for mechanistic investigation. Alternatively, mechanistic modelling provides a promising approach to integrate these interconnected physiological and physicochemical processes and evaluate their collective influence on treatment outcomes (6). Through a series of physics-informed governing equations, mechanistic models can systematically describe drug delivery, oxygen transfer, vascular adaptation, and tumour responses, as well as the reciprocal interactions among these processes. For instance, Stephanou and colleagues developed a mathematical model to identify the conditions that maximise chemotherapeutic drug uptake in solid tumours, in which the vascular network was represented explicitly (7). Kohandel and colleagues developed mathematical models to investigate the co-delivery of antiangiogenic and cytotoxic agents and their effects on tumour cells and the intratumoural vascular network (8). Their following study highlighted the importance of treatment scheduling and temporal targeting in determining the efficacy of combination therapy (9). Subsequently, Zhan numerically evaluated the drug availability of different cytotoxic agents administered in combination with antiangiogenic drugs through convection-enhanced delivery for the treatment of brain tumours (10). Building upon this work, Bhandari and colleagues further investigated the influence of dosing regimens on combination therapy using patient-specific brain tumour data (11). Despite these advances, existing models have generally focused on specific aspects of combination therapy. There is a lack of studies that have simultaneously considered systemic pharmacokinetics, perfusion-mediated transport, liposomal drug delivery, oxygen transport, vascular normalisation, and tumour cell kinetics within a unified mechanistic framework capable of characterising the coupled processes governing treatment outcome.

In this study, a mechanistic mathematical model is applied to investigate the combination therapy consisting of antiangiogenic treatment and liposomal chemotherapy. The model integrates systemic pharmacokinetics, tumour drug delivery, oxygen transport, microvascular dynamics, and tumour cell kinetics through a system of coupled compartmental equations. By explicitly accounting for the influence of antiangiogenesis on blood perfusion and transvascular transport of drugs and oxygen, the model enables evaluation of the coupled mechanisms underlying combination treatment. The proposed framework provides insights into the interplay between vascular remodelling and drug delivery and may facilitate the rational optimisation of therapeutic strategies involving antiangiogenic and liposomal anticancer agents.

## 2. Methods and Materials

### 2.1. Mathematical model

The mechanistic model consists of interconnected sub-modules describing drug transport, oxygen transport, microvascular remodelling, and tumour cell dynamics. These processes are coupled through the tumour microenvironment, where vascular function regulates both drug and oxygen transport, while therapeutic interventions alter microvascular and cellular dynamics.

#### 2.1.1. Transport model of chemotherapeutic drug

The transport and disposition of the chemotherapeutic agent in the liposome-encapsulated, free, and protein-bound forms are described using a compartmental mass-balance framework (12,13). The module incorporates liposomal drug release and reversible binding to proteins in the systemic circulation and tumour region.

##### 2.1.1.1. Liposome-encapsulated drug

Liposomal chemotherapeutic drug (lip) is administered intravenously into the systemic plasma (sp) over an infusion period of *T*^lip^. Following administration, the liposomes undergo exchange with the tumour plasma (tp) via blood perfusion, local payload release, and systemic clearance. The liposomal drug concentration in the systemic plasma, 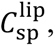 is therefore governed by

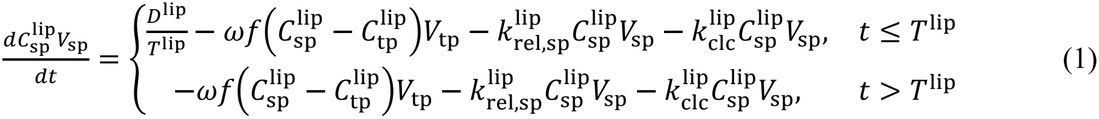

where *D*^lip^ denotes the administered dose. *V*_sp_ and *V*_tp_ are the volumes of systemic plasma and tumour plasma, respectively. *ω* is the blood perfusion rate between the two compartments, and *f* represents the antiangiogenesis-induced modulation. 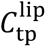 is the liposome concentration in the tumour plasma. 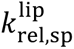 and 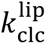 denote the local drug release rate and plasma clearance rate, respectively. *t* is time.

Liposomes entering the tumour plasma through blood perfusion may subsequently extravasate across the microvascular wall into the tumour tissue. Simultaneously, the encapsulated drug may be released within this compartment. The liposome concentration in the tumour plasma, 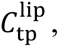 is therefore described by

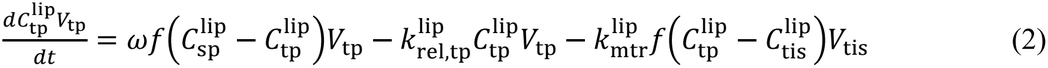

in which 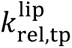 is the release rate of the encapsulated drug within the tumour plasma. 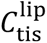 denotes the liposome concentration in the tumour tissue. The transvascular transfer rate of liposomes is given by 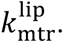 The antiangiogenic effect is incorporated through the factor *f*. *V*_tis_ is the volume of tumour tissue.

After extravasation into the tumour tissue, liposomes may release their encapsulated payload locally. The concentration of liposomes within the tumour tissue, 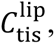 is obtained from

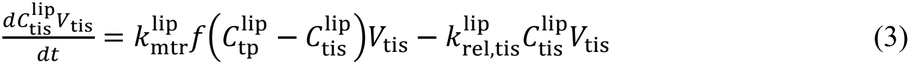

in which 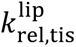 is the drug release rate within the tumour tissue.

##### 2.1.1.2. Released drug

Upon release from the liposomes, the chemotherapeutic agent enters the systemic circulation in its free form (fd). The free drug exchanges with the tumour plasma through blood perfusion, undergoes systemic elimination, and reversibly binds to plasma proteins (bd). The free drug concentration in the systemic plasma, 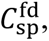 is therefore described by

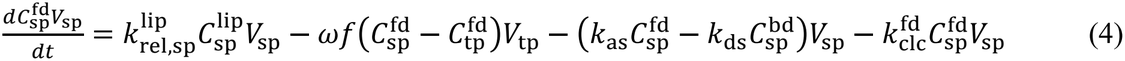

where 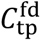 is the free drug concentration in the tumour plasma and 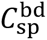 denotes the protein-bound drug concentration in the systemic plasma. *k*_as_ and *k*_ds_ are the association and dissociation rate constants for protein binding, respectively. 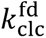 is the plasma clearance rate of the free drug.

The concentration of protein-bound drug, 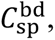 in the systemic plasma is governed by (14)

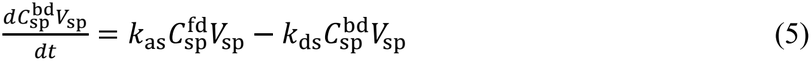

The binding of doxorubicin to albumin is modelled using pseudo-first-order association kinetics. This formulation assumes that albumin is present in sufficient excess for the concentration of available binding sites to remain approximately constant. Consequently, the depletion of available binding sites and binding-site saturation are neglected in the present model.

The free drug concentration in the tumour plasma, 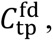 is determined by perfusion-mediated exchange with systemic plasma, local release from liposomes, reversible protein binding, and transvascular transport into tumour tissue:

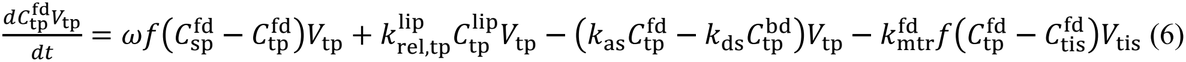

where 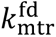 is the transvascular transfer rate of free drug. 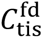 is the free drug concentration in the tumour tissue. The bound drug concentration in the tissue plasma 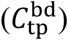 can be obtained by

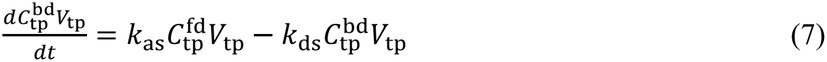

The free drug concentration in the tumour tissue, 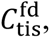 is determined by transvascular transport, local release from liposomes, reversible protein binding, and elimination due to degradation and irreversible interactions within the tumour microenvironment. Accordingly, this concentration is determined by

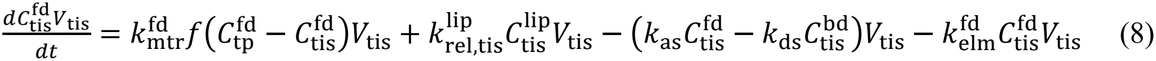

where 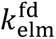 is the effective elimination rate constant of free drug in the tumour tissue. The local concentration of bound drug, 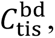 is controlled by

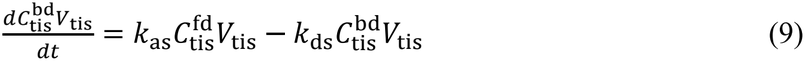

#### 2.1.2. Transport model of antiangiogenic drug

The antiangiogenic agent is administered intravenously over an infusion duration of *T*^aa^. Following administration, the drug exchanges with the tumour plasma through blood perfusion and is removed from the systemic circulation via plasma clearance. The concentration in the systemic plasma, 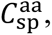 is therefore described by

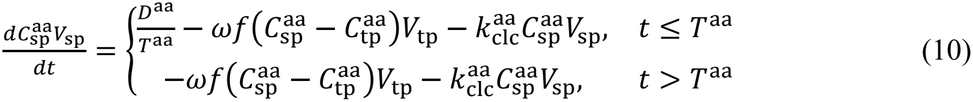

where 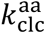 denotes the plasma clearance rate. 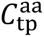 is the drug concentration in the tumour plasma, which is governed solely by perfusion-mediated exchange with the systemic plasma, as

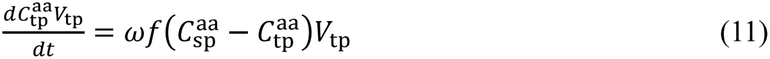

#### 2.1.3. Oxygen transport model

Oxygen is transported from the systemic circulation to the tumour tissue through two sequential processes: perfusion-mediated transfer to the tumour microvasculature and transvascular transport across the microvascular wall. Importantly, oxygen exists in blood in two forms: dissolved oxygen in plasma and oxygen reversibly bound to haemoglobin within red blood cells. Owing to the rapid kinetics of haemoglobin association and dissociation, these two forms are assumed to remain in local equilibrium. However, only dissolved oxygen is capable of directly crossing the microvascular wall and entering the tumour tissue.

The total oxygen concentration in the tumour tissue plasma, 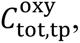 is therefore governed by:

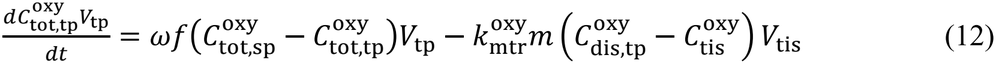

where 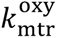 is the oxygen transvascular mass transfer coefficient. Because oxygen is a small nonpolar molecule with extremely high vascular permeability (15), the resistance associated with the vessel wall is negligible compared with diffusion. Consequently, oxygen transport is primarily limited by the available microvascular surface area rather than vessel-wall permeability. The transfer coefficient is therefore modulated by the dimensionless microvascular density parameter, *m*.

The total oxygen concentration in systemic plasma, 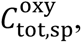 is given by the sum of dissolved oxygen and haemoglobin-bound oxygen (16),

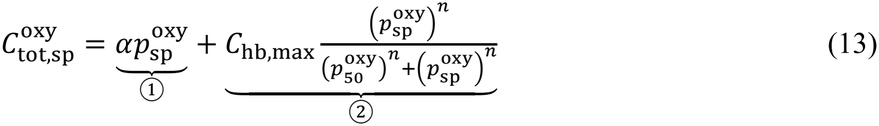

where term ① represents dissolved oxygen and term ② describes haemoglobin-bound oxygen according to the Hill equation. 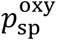 is the oxygen partial pressure in systemic plasma, *α* is the oxygen solubility coefficient. *C*_hb,max_ is the maximum oxygen-binding capacity of haemoglobin, 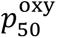 is the oxygen partial pressure corresponding to 50% haemoglobin saturation, and *n* is the Hill coefficient. 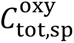 is assumed to be constant over time.

The total oxygen concentration in tumour plasma, 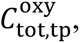 can be calculated using **Equation (13)**, subject to the oxygen partial pressure in the tissue plasma 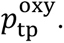 Noting that the concentration of dissolved oxygen in tumour plasma 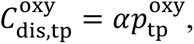 **Equation (12)** can be reformulated as

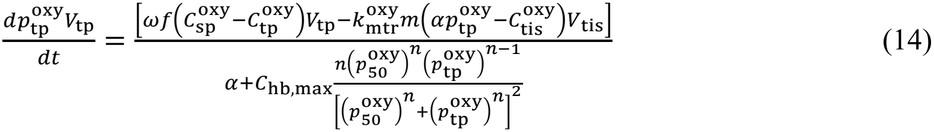

The oxygen concentration in tumour tissue, 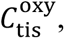 is determined by transvascular transfer and cellular consumption, as

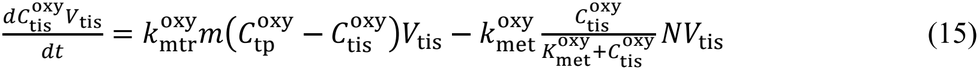

where 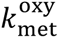 is the maximum oxygen consumption rate of a single tumour cell, and 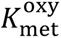 is the Michaelis constant for oxygen consumption, and *N* is the tumour cell density.

#### 2.1.4. Microvasculature dynamics and Antiangiogenesis

A dimensionless variable *m* is introduced to represent the relative microvascular density within the tumour. Its evolution is governed by the reported model (8), as

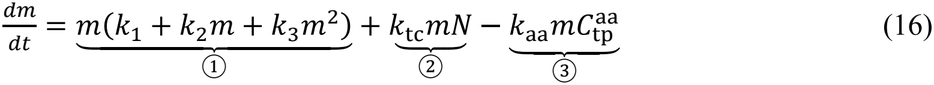

Term ① represents the intrinsic microvascular growth and regression processes under physiological conditions in a lumped manner. The corresponding dynamics are governed by the parameters *k*_1_, *k*_2_, and *k*_3_, which collectively characterise intrinsic vascular growth behaviour. Term ② accounts for the additional angiogenesis stimulated by tumour cells, where *k*_tc_ denotes the tumour-induced angiogenic rate constant. Consequently, in the absence of tumour-induced angiogenesis, **Equation (16)** possesses two equilibrium states: a lower equilibrium at *m* = 0, corresponding to the absence of vasculature; an upper equilibrium at *m* = 1, representing the normal physiological vascular density in living tissues. In tumour tissues, however, the angiogenic stimulus provided by tumour cells shifts the upper equilibrium towards a higher vascular density. This behaviour is consistent with experimental observations that tumour tissues generally exhibit increased microvascular density relative to the surrounding healthy tissue (17). Term ③ describes the vascular normalisation effect induced by antiangiogenic therapy, which counteracts tumour-driven angiogenesis and regulates the evolution of the tumour vasculature during treatment. *k*_aa_ quantifies antiangiogenic drug efficacy. The tumour plasma volume is assumed to scale proportionally with microvascular density according to *V*_tp_(*t*) = *V*_tp,0_ *m*⁄*m*_0_, where *m*_0_ reflects the initial microvascular density. The corresponding tumour tissue volume is *V*_tis_ = *V*_tum_ − *V*_tp_. The tumour region volume is *V*_tum_ = 4*πr*^3^⁄3, where *r* is the equivalent tumour radius; therefore, the initial vascular volume of the tumour is *V*_tp,0_ = *V*_tum_*ε*_tp,0_, in which *ε*_tp,0_ is the initial plasma volume fraction.

Antiangiogenic therapy promotes vascular normalisation through mechanisms including vessel pruning, reduced vascular tortuosity, and improved vascular functionality. Consequently, blood perfusion may increase despite a reduction in vessel density, due to the decreased resistance to blood flow within the tumour vasculature. In addition, vascular normalisation has been reported to enhance transvascular transport (18). To account for these effects, a modulation factor, *f*, is introduced to represent the influence of vascular normalisation on transvascular transport and blood perfusion, as

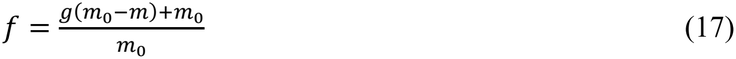

where *g* is the vascular normalisation sensitivity coefficient, characterising the extent to which vascular normalisation alters transvascular transport and blood perfusion. This formulation can capture the transient enhancement of drug and oxygen transport between compartments resulting from vascular normalisation. Furthermore, it describes the progressive loss of this transport advantage during vascular regrowth and the eventual reduction in inter-compartmental transport once microvascular density rises beyond its pre-treatment level.

#### 2.1.5. Tumour cell dynamics

Tumour cell density *N* evolves according to oxygen-dependent proliferation and drug-induced cytotoxicity, based on a model integrating two previously published frameworks (8,19), as

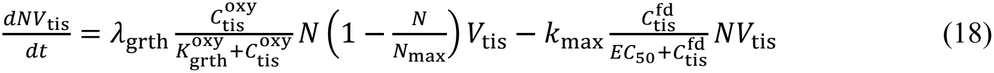

where *λ*_grth_ is the maximum tumour cell proliferation rate. 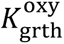 is the oxygen concentration corresponding to half-maximal cell proliferation. *N*_max_ is the tumour carrying capacity. *k*_max_ is the maximum drug-induced killing rate, and *EC*_50_ is the free drug concentration producing half-maximal cytotoxicity.

### 2.2. Parameterisation

Liposomal doxorubicin and bevacizumab are selected as the representative chemotherapeutic and antiangiogenic agents (20,21). The model parameters representing the drug and tissue properties, together with their sources, are summarised in **Table 1**. It is assumed that liposomes release their payload only after entering the tumour region, namely the tumour plasma and tumour tissue, in this baseline study. This assumption is consistent with the emerging paradigm of localised drug delivery, in which drug release is preferentially confined to the tumour. To assess the influence of this assumption, the effect of the release location on model predictions is further examined in a later section. The patient is assumed to have a body weight (*BW*) of 70 kg, and the surface area of the patient’s body (*BSA*) can be calculated (22) by *BSA* = 1.73 (*BW*⁄70 kg)^0.73^ m^2^. The selection of the key transport parameters of liposomes is justified below.

**Table 1.**
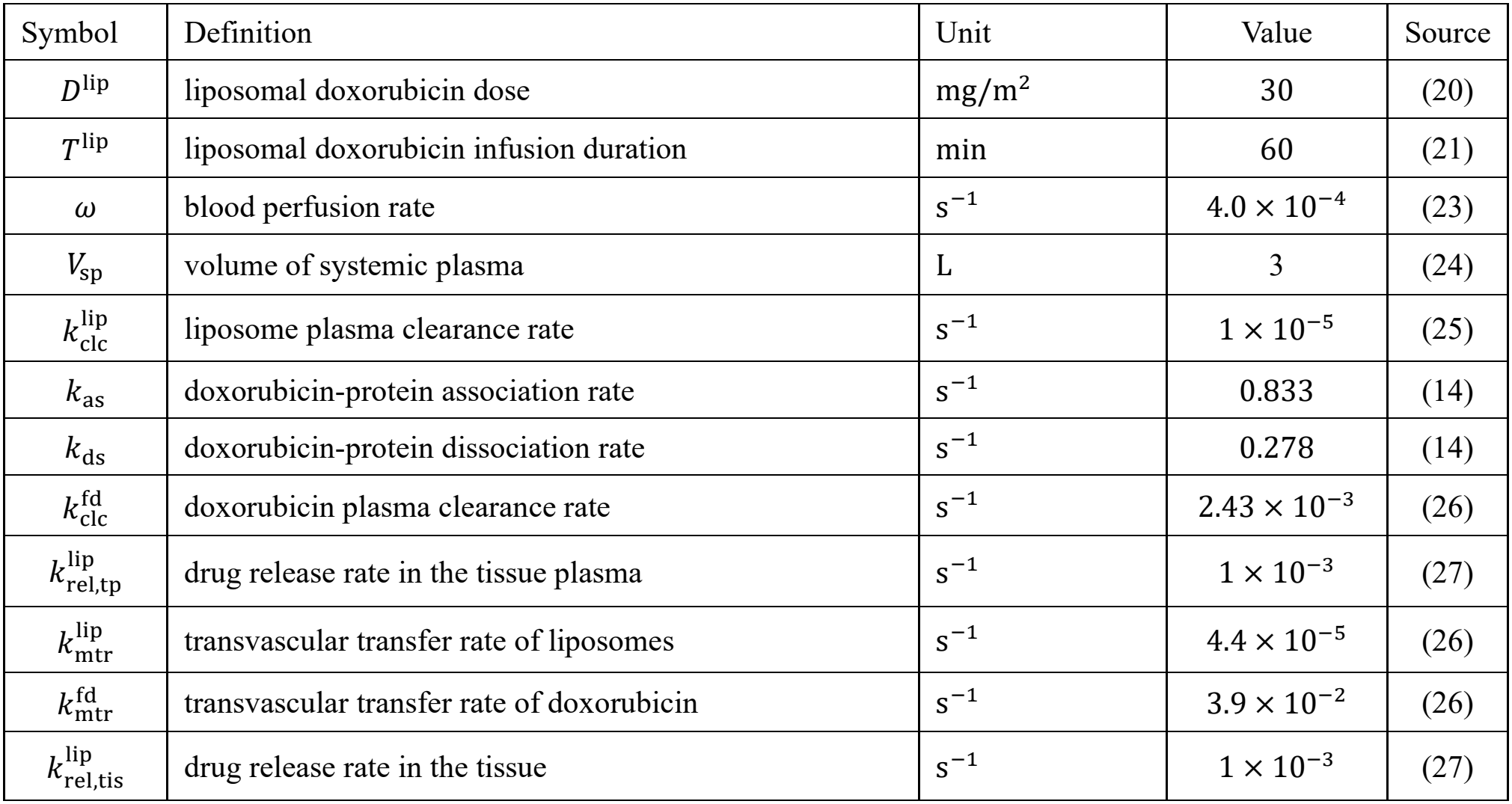
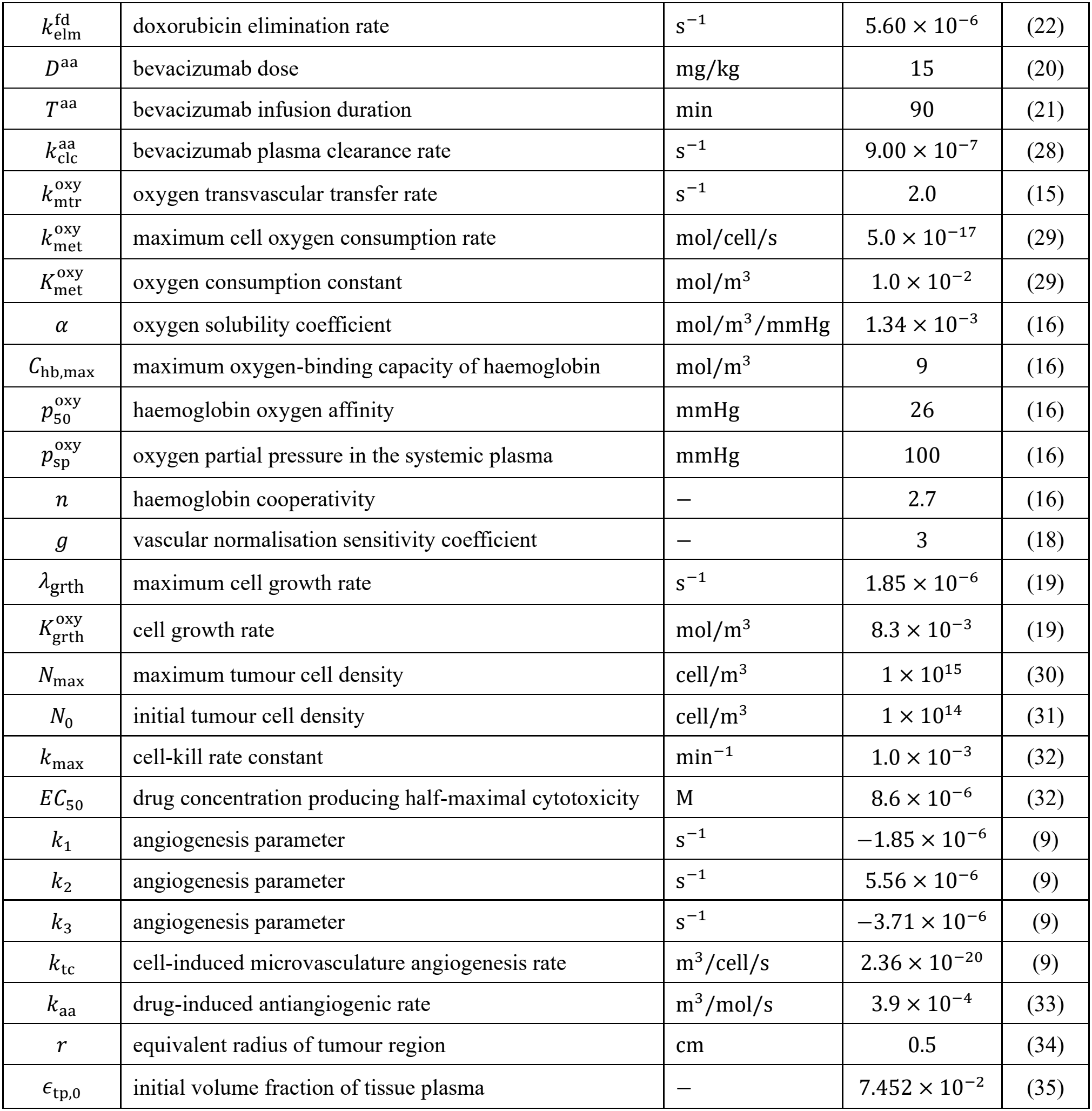
Model parameters.

#### 2.2.1. Drug release rate from liposomes

The release rate of drugs from liposomes characterises the intrinsic timescale over which liposomes release the payload, with larger values corresponding to faster drug release. As a key parameter governing therapeutic efficacy (36,37), it can change over a broad range depending on formulation, fabrication strategy, and environmental conditions. Liposomes were reported to provide sustained release over several days to weeks (38). In comparison, thermosensitive liposomes can discharge their cargo within seconds once the tissue temperature exceeds a phase-transition threshold (39). To encompass the magnitudes reported in the literature, a parametric range of 1.0 × 10^−6^ s^−1^ to 1.0 × 10^−2^ s^−1^ is adopted to evaluate its impact. The baseline value is 1.0 × 10^−3^ s^−1^, representing an intermediate release timescale.

#### 2.2.2. Plasma clearance rate of liposomes

This plasma clearance rate reflects the elimination of liposomes from the systemic plasma through phagocytic uptake and organ sequestration. Surface modification, particularly PEGylation, is widely employed to prolong circulation time and reduce immune recognition. Reported clearance rates (25,40,41) for PEGylated liposomes span 3.9 × 10^−6^ s^−1^ and 4.3 × 10^−6^ s^−1^, and 8.2 × 10^−5^ s^−1^. Stealth liposomes (42) were found to have a plasma clearance of approximately 3.1 × 10^−4^ s^−1^. Accordingly, a baseline value of 1.0 × 10^−5^ s^−1^ is selected, and a sensitivity range from 1.0 × 10^−6^ s^−1^ to 1.0 × 10^−3^ s^−1^ is explored. The upper bound represents rapidly cleared, non-PEGylated liposomes with short systemic residence times.

#### 2.2.3. Vascular permeability of liposomes

Vascular permeability of liposomes 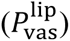 refers to their ability to cross the microvasculature wall. It has been found to vary from the order *O*(10^−7^) m⁄s to *O*(10^−11^) m⁄s in both the in vivo experiments (43) and theoretical analyses (44), presenting strong dependences on the liposome dimension, location and type of tumours, pore size on vessel wall and duration after infusion, etc. Therefore, the influence of liposome vascular permeability is examined in this range in this study. The reported liposomal vascular permeability (26) of 3.4 × 10^−9^ m⁄s is adopted as the baseline. The transvascular transfer rate of liposomes, 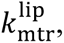 can be calculated by 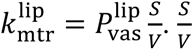 is the surface area of the microvasculature wall per tissue volume; it is set to be 130 cm^−1^ in this study (45).

### 2.3. Numerical method

The mechanistic model is implemented in COMSOL Multiphysics. Prior to treatment simulations, the microvasculature dynamics and oxygen transport models are solved to steady state to establish the initial tumour microenvironment, subject to the initial tumour cell density given in **Table 1**. The resulting microvasculature density and oxygen concentration are then incorporated into the full model as the initial conditions for transient simulations of the combination therapy. Drug concentrations in all compartments are set to be zero at the beginning of the therapy. A relative tolerance of 1 × 10^−5^ is adopted to ensure simulation convergence.

### 2.4. Quantitative performance indicators

The outcomes of drug delivery under different treatment scenarios are evaluated using the following quantitative indicators.

#### (1) Area under the curve

The area under the time-course curve (*AUC*) of a given parameter (*X*) is commonly used to quantify cumulative exposure to the corresponding factor over a specified period (*T*). It is defined as

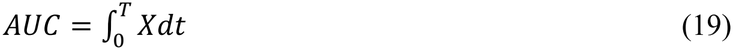

In this study, *AUC* is calculated for three parameters: the free drug concentration in systemic plasma 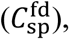 the free drug concentration in tumour tissue 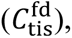 and the oxygen concentration in tumour tissue 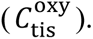 These indicators, 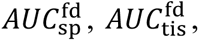 and 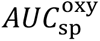 quantify systemic drug exposure, intratumoural drug exposure, and tumour oxygen exposure, respectively.

#### (2) Peak concentration

The maximum free drug concentration in tumour tissue 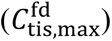 is used to characterise the peak intratumoural drug concentration achieved during treatment.

#### (3) Tumour cell-killing efficacy

The minimum tumour cell density attained during treatment (*N*_min_) is used to quantify the maximum reduction in tumour cell density. In addition, the time at which tumour cell density begins to increase following its decline (*T*_rgr_) is used to characterise the duration of tumour cell suppression.

## 3. Results

### 3.1. Baseline study

Liposomal doxorubicin and bevacizumab are administered into the systemic plasma according to the dosing regimen and parameters listed in **Table 1**. **Figure 1** illustrates the time courses of drug concentrations in the different compartments. Following intravenous administration, liposomal doxorubicin rapidly reaches its peak concentration in the systemic plasma and subsequently declines after the completion of infusion. Similar temporal profiles are observed in the tumour plasma and tumour tissue. However, as downstream compartments in the transport pathway, the peak concentrations progressively decrease from the systemic circulation to the tumour vascular compartment and finally to the tumour tissue. The predicted concentrations of free doxorubicin in the tumour plasma and tumour tissue are nearly identical throughout the treatment period, suggesting rapid equilibration across the tumour microvascular wall. In contrast, the concentration of free doxorubicin in the systemic plasma remains substantially lower. This behaviour results from the delivery regimen in which drug release occurs exclusively within the tumour region. Consequently, free doxorubicin present in the systemic circulation originates primarily from transport from the tumour plasma compartment and is further subjected to systemic plasma clearance. The combination of these processes significantly reduces systemic exposure to free doxorubicin, thereby potentially limiting drug accumulation in healthy tissues and reducing chemotherapy-related toxicity and the risks of side effects. Quantitative analysis further demonstrates that the temporal profiles of protein-bound doxorubicin closely follow those of free doxorubicin in all compartments, with concentrations approximately three times higher than the corresponding free-drug levels. This observation is consistent with previous reports indicating that approximately 75% of doxorubicin is bound to plasma proteins (46). Because the association and dissociation rates between doxorubicin and albumin are sufficiently rapid, as listed in **Table 1**, the bound and free drug concentrations remained in near equilibrium throughout the simulations. For clarity, the concentrations of bound doxorubicin are therefore not shown in **Figure 1**.

**Figure 1.**
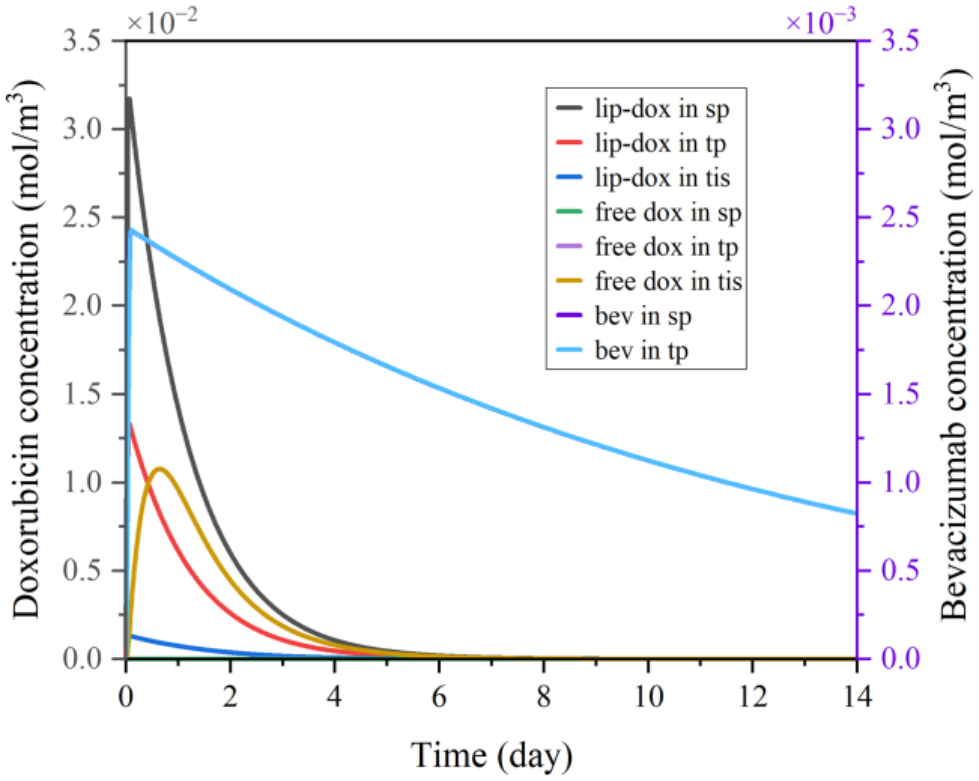
Time courses of chemotherapeutic and antiangiogenic drug concentrations in different compartments. Bevacizumab also rapidly approaches its peak concentration following administration and gradually declines thereafter. The predicted bevacizumab concentrations in the systemic plasma and tumour vascular plasma are nearly identical, reflecting efficient transport between these compartments through blood perfusion. Since bevacizumab elimination occurs primarily through systemic plasma clearance, residual drug remains in the circulation after two weeks.

**Figure 2** presents the predicted evolution of the tumour microenvironment and treatment response during combination therapy. As shown in **Figure 2**(a), the initial *m* is approximately 1.5854, which is greater than the physiological value of 1.0 in normal tissues due to the tumour cell-induced angiogenesis. After administration, microvascular density decreases rapidly following treatment initiation due to the combined effects of bevacizumab-induced antiangiogenic activity and doxorubicin-mediated tumour cell killing. Specifically, as the concentration of bevacizumab increases, angiogenic signalling is suppressed, leading to vascular normalisation. Simultaneously, the reduction in tumour cell population caused by doxorubicin-induced cytotoxicity weakens tumour-driven angiogenic signalling, thereby shifting the balance towards intrinsic vascular regression. After drug administration ceases, bevacizumab and doxorubicin concentrations gradually decline, leading to a progressive reduction in the strength of vascular normalisation. Meanwhile, tumour cells continue to stimulate angiogenesis and microvascular formation, although their density is reduced. Consequently, once the drug effects become sufficiently weak, microvascular density begins to recover despite the continued presence of residual bevacizumab in the blood circulation, which is illustrated in **Figure 1**.

**Figure 2.**
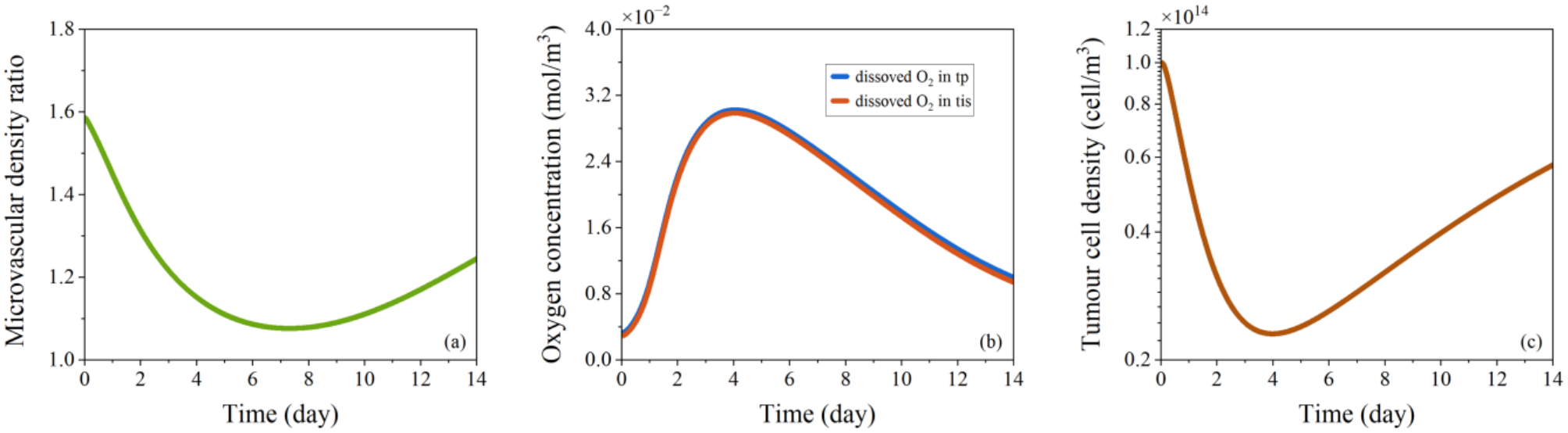
Temporal evolution of therapeutic effects. (a) Antiangiogenic effect, defined by the parameter *m*, reflecting the change in microvasculature density, (b) oxygen concentration, and (c) tumour cell density.

The corresponding oxygen dynamics are shown in **Figure 2**(b). The dissolved oxygen concentration within the tumour increases rapidly following treatment initiation and subsequently reaches a peak. This behaviour results from the decreased oxygen consumption due to the reduced tumour cells and vascular normalisation. Although the reduction in microvascular density decreases the total vessel surface area available for oxygen exchange, the accompanying improvement in blood perfusion enhances oxygen delivery to the tumour plasma. As a result, overall oxygen availability within the tumour region increases. Following the peak, oxygen concentrations gradually decline due to both the diminishing antiangiogenic effect and the oxygen demand associated with tumour regrowth. Furthermore, oxygen concentrations in the tumour plasma and tumour tissue remain similar throughout the combination therapy, reflecting the high permeability of dissolved oxygen across the microvascular wall.

The evolution of tumour cell density is presented in **Figure 2**(c). Immediately after treatment initiation, tumour cell density decreases rapidly owing to doxorubicin-induced cell killing. In addition to the direct cytotoxic effect of chemotherapy, tumour growth is influenced by oxygen availability, which regulates cell proliferation. Consequently, the improved oxygenation resulting from vascular normalisation also promotes tumour cell proliferation. As treatment progresses, doxorubicin concentrations decline rapidly, as shown in **Figure 1**. Once the drug-induced cell killing rate falls below the proliferation rate, tumour cell density begins to increase again. The comparison of **Figures 2**(a) and (c) further indicates that tumour regrowth commences before the maximum antiangiogenic effect is reached. This is primarily because tumour cell killing is directly determined by the doxorubicin concentration, whereas reduction in microvascular density is subject to the combined influence of tumour cell-induced angiogenesis and bevacizumab-mediated antiangiogenic effects.

### 3.2. Comparison among treatment strategies

To evaluate the therapeutic effects, three treatment strategies are considered and compared against an untreated control, including antiangiogenic therapy, liposomal chemotherapy, and combination therapy. **Figure 3** presents the predicted drug availability in the different compartments. The comparison between the chemotherapy and combination therapy is shown in **Figure 3**(a) and (b) for liposomal and free doxorubicin, respectively. The results show that the combination treatment slightly increases the concentrations of liposomal doxorubicin in the systemic plasma, tumour plasma, and tumour tissue. Consequently, the accumulation of free doxorubicin in these compartments is also enhanced. In particular, combination therapy produces a higher peak concentration of free drug within the tumour region. This improvement is primarily attributed to the enhancement of transvascular drug transport and blood perfusion induced by the antiangiogenic effect. For the systemic plasma compartment, the underlying mechanism is more complex. Although increased blood perfusion is expected to promote drug transport into the tumour and thereby reduce systemic drug availability, the total amount of drug entering the tumour also depends on the vascular volume within the tumour. Under combination therapy, vascular normalisation results in a more significant reduction in the overall vascular volume. Compared to chemotherapy alone, while the further enhancement of blood perfusion promotes drug transport from the systemic circulation to the tumour in the combination therapy, the concomitant further reduction in vascular volume exerts a stronger limiting effect on the total amount of drug entering the tumour plasma. As a result, during the period of increasing drug concentration, the latter effect largely compensates for the former, leading to an increase in the systemic drug concentrations. **Figure 3**(c) shows the comparison between the antiangiogenic therapy and the combination therapy. A similar trend is observed for bevacizumab, whose concentrations in both the systemic plasma and tumour vascular plasma are increased under combination therapy. This is also owing to the competition between the effects of the reduced vascular volume and enhanced blood perfusion.

**Figure 3.**
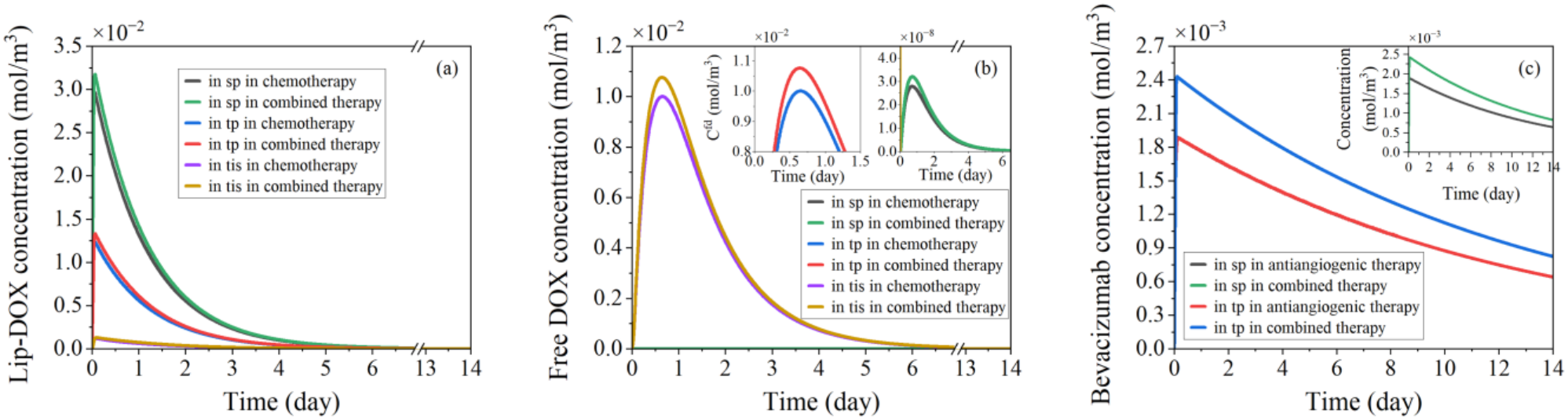
Time courses of chemotherapeutic and anti-angiogenic drug concentrations under different treatment scenarios. The concentrations of (a) liposomal doxorubicin, (b) free doxorubicin, and (c) bevacizumab. Subplots (a) and (b) show the results for chemotherapy and combination therapy, whereas panel (c) shows the results for anti-angiogenic therapy and combination therapy. This is because the corresponding drugs are not administered in the anti-angiogenic therapy and chemotherapy scenarios, respectively.

**Figure 4** illustrates the corresponding therapeutic responses. As shown in **Figure 4**(a), microvascular density gradually increases in the absence of treatment owing to continuous tumour-cell-induced angiogenesis. Administration of bevacizumab effectively reduces microvascular density and promotes vascular normalisation during the early stage of antiangiogenic treatment. However, because the antiangiogenic agent does not directly affect tumour cells, tumour-driven angiogenic stimulation remains active. Consequently, as bevacizumab concentrations decline over time, microvascular density gradually increases again. The simulations further indicate that chemotherapy alone also reduces microvascular density. This effect arises because the cytotoxic drug eliminates tumour cells and thereby suppresses tumour-induced angiogenesis. In addition, the intrinsic vascular regression mechanism, covered by the term ① in **Equation (16)**, contributes to the reduction in microvascular density. More importantly, the most pronounced decrease in microvascular density is observed under combination therapy. It is worth noting that the improvement exceeds the simple additive effects of antiangiogenic therapy and chemotherapeutic therapy, indicating a synergistic interaction between the two treatment modalities.

**Figure 4.**
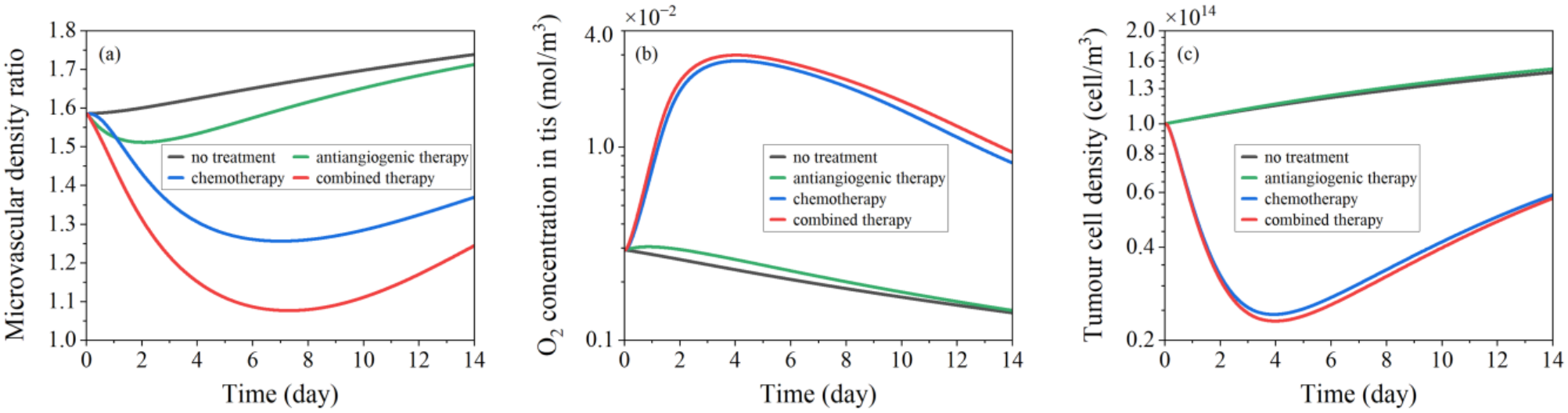
Temporal evolution of therapeutic effects under different treatment strategies. (a) Antiangiogenic effect, (b) oxygen concentration, and (c) tumour cell density.

**Figure 4**(b) presents the evolution of oxygen concentration within the tumour. In the absence of treatment, oxygen availability gradually decreases because the growing tumour cell population continuously increases oxygen consumption. Antiangiogenic therapy enhances tumour oxygenation by improving blood perfusion and oxygen delivery. Chemotherapy also increases oxygen availability within the tumour. In addition to the improvement in perfusion, the substantial reduction in tumour cell density can greatly decrease oxygen consumption. In contrast, combination therapy further enhances tumour oxygenation through the combined effects of additional increases in oxygen supply and further reductions in oxygen demand.

**Figure 4**(c) shows the temporal evolution of tumour cell density under the different treatment strategies. As expected, tumour cell density gradually increases in the untreated case. When only the effect of oxygen availability on tumour growth is considered, antiangiogenic therapy slightly accelerates tumour proliferation because of the improved oxygenation within the tumour microenvironment. Chemotherapy alone rapidly reduces tumour cell density following the accumulation of doxorubicin within the tumour. However, as drug concentrations subsequently decline, tumour regrowth occurs. Owing to the increased availability of doxorubicin within the tumour region, as shown in **Figure 3**, combination therapy induces greater tumour cell killing and achieves superior tumour control compared with either monotherapy. These results suggest that vascular normalisation enhances the delivery and efficacy of liposomal chemotherapy, thereby improving the overall therapeutic outcome of combination treatment.

**Table 2** provides a quantitative comparison of key drug delivery outcomes across different treatment strategies. The comparison across the treatment strategies shows that, although combination therapy may increase systemic plasma drug exposure compared with chemotherapy alone, it achieves greater drug exposure within the tumour over time and further delays tumour regrowth. In addition, combination therapy yields the greatest improvement in oxygen exposure within the tumour among all treatment strategies, which may help alleviate tumour hypoxia.

**Table 2.** Quantitative evaluation of drug delivery under different treatment strategies.

| Treatment strategy | $AUC_{\text{sp}}^{\text{fd}} \left(\frac{\text{mol}}{\text{m}^3}\text{day}\right)$ | $AUC_{\text{tis}}^{\text{fd}} \left(\frac{\text{mol}}{\text{m}^3}\text{day}\right)$ | $C_{\text{tis,max}}^{\text{fd}} \left(\frac{\text{mol}}{\text{m}^3}\right)$ | $AUC_{\text{tis}}^{\text{oxy}} \left(\frac{\text{mol}}{\text{m}^3}\text{day}\right)$ | $N_{\text{min}} \left(\frac{\text{cells}}{\text{m}^3}\right)$ | *T*<sub>rgr</sub> (day) |
|---|---|---|---|---|---|---|
| No treatment | 0 | 0 | 0 | 2.84 × 10<sup>−2</sup> | 1.00 × 10<sup>14</sup> | 0 |
| Chemotherapy | 5.75 × 10<sup>−8</sup> | 1.93 × 10<sup>−2</sup> | 1.00 × 10<sup>−2</sup> | 2.51 × 10<sup>−1</sup> | 2.42 × 10<sup>13</sup> | 3.91 |
| Antiangiogenic therapy | 0 | 0 | 0 | 3.09 × 10<sup>−2</sup> | 1.00 × 10<sup>14</sup> | 0 |
| Combination therapy | 6.51 × 10<sup>−8</sup> | 2.05 × 10<sup>−2</sup> | 1.08 × 10<sup>−2</sup> | 2.75 × 10<sup>−1</sup> | 2.30 × 10<sup>13</sup> | 3.96 |

### 3.3. Release location

Recent advances in drug delivery systems enable spatially controlled drug release through external and/or internal stimuli, thereby improving the precision and efficacy of therapeutic interventions. To investigate the influence of drug release location on treatment outcome, three release scenarios are considered: Scenario 1, non-specific release occurring throughout the body immediately following administration, including the systemic plasma, tumour plasma, and tumour tissue; Scenario 2, tumour-region-specific release occurring within the tumour plasma and tumour tissue; and Scenario 3, tumour-tissue-specific release occurring exclusively within the tumour tissue.

**Figure 5** presents the predicted drug concentration profiles under the three release scenarios. The simulations indicate that drug release within the systemic plasma rapidly depletes the liposomal drug concentration in this compartment, resulting in substantially reduced liposome concentrations in both the tumour plasma and tumour tissue. In contrast, restricting drug release to the tumour region effectively preserves circulating liposomes within the systemic plasma, thereby facilitating greater liposome accumulation within the tumour. Consequently, both Scenario 2 and Scenario 3 produce higher liposomal concentrations in the tumour plasma and tumour tissue than Scenario 1. Notably, Scenario 3 generates the highest liposome concentrations within the tumour plasma and tumour tissue. Since drug release occurs exclusively after liposomes enter the tumour tissue, liposome depletion within the tumour plasma compartment is reduced, leading to elevated liposome concentrations in the tumour vasculature. This increase enhances the transvascular concentration gradient and promotes further liposome transport into the tumour tissue.

**Figure 5.**
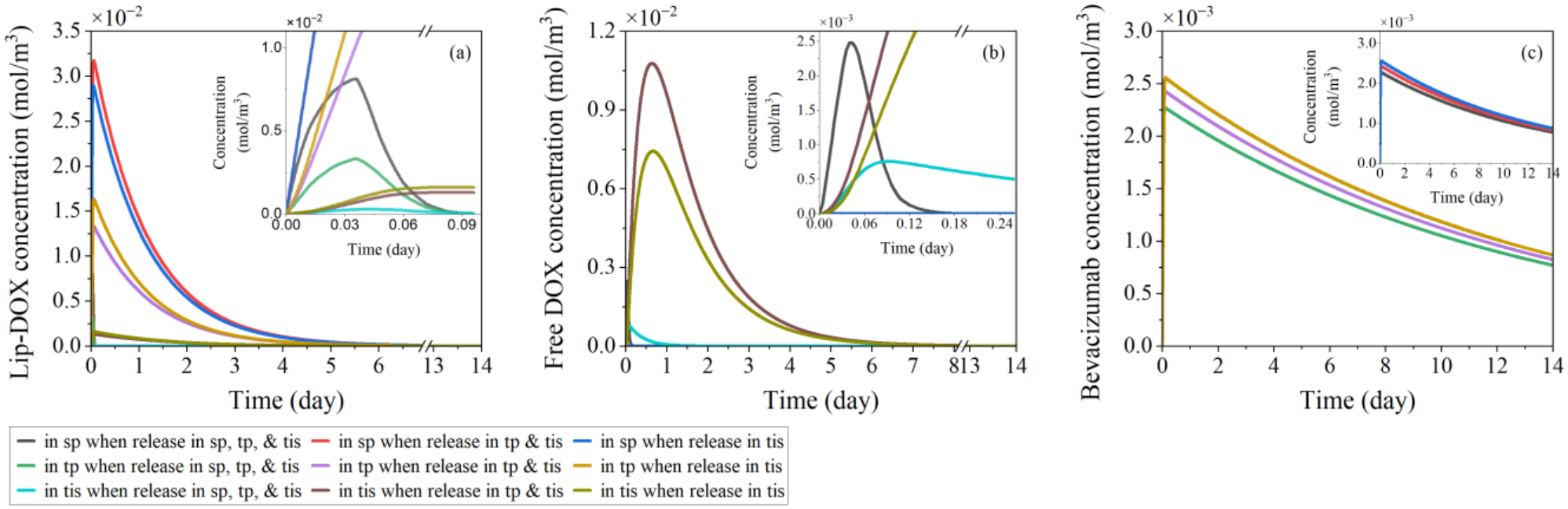
Time courses of chemotherapeutic and anti-angiogenic drug concentrations under different release locations. The concentrations of (a) liposomal doxorubicin, (b) free doxorubicin, and (c) bevacizumab. The free doxorubicin concentration in the tumour plasma and tumour tissue is nearly identical under each scenario; therefore, they overlap.

The results shown in **Figure 5**(b) demonstrate that Scenario 2 achieves the greatest accumulation of free doxorubicin within the tumour tissue. Drug release within the tumour plasma directly increases the local concentration of free doxorubicin, thereby enhancing transvascular transport into the tumour tissue through an increased concentration gradient across the microvasculature wall. Because free doxorubicin exhibits a substantially higher transvascular transfer rate than liposomes, as shown in **Table 1**, this mechanism is more effective than relying on enhanced liposome transport across the vascular wall. Consequently, despite the higher liposome accumulation in the tumour region observed in Scenario 3, the concentration of free doxorubicin within the tumour tissue reaches its maximum under Scenario 2. Moreover, the highest bevacizumab availability occurs in Scenario 3, followed by Scenario 2 and Scenario 1.

**Figure 6** illustrates the corresponding therapeutic responses. As shown in **Figure 6**(a), the strongest suppression of microvascular density is achieved under Scenario 2. The elevated concentration of free doxorubicin within the tumour tissue results in the greatest tumour cell killing, thereby reducing tumour-induced angiogenesis and further limiting microvascular growth. The antiangiogenic effects are weaker in Scenario 3 and Scenario 1, respectively. Notably, although Scenario 2 produces the most effective vascular normalisation and consequently the greatest improvement in blood perfusion, a competing mechanism also exists. The reduction in microvascular density decreases the overall vascular volume within the tumour, thereby limiting the total amount of drug that can enter the tumour vasculature. As a result, the peak bevacizumab concentration in the tumour plasma under Scenario 2 is lower than that observed in Scenario 3. Meanwhile, bevacizumab retained within the systemic circulation is subjected to plasma clearance, leading to the concentration profiles shown in **Figure 5**(c), where the systemic bevacizumab concentration remains higher in Scenario 3 than in Scenario 2. These findings highlight the competing roles of different drug transport mechanisms in determining drug accumulation.

**Figure 6.**
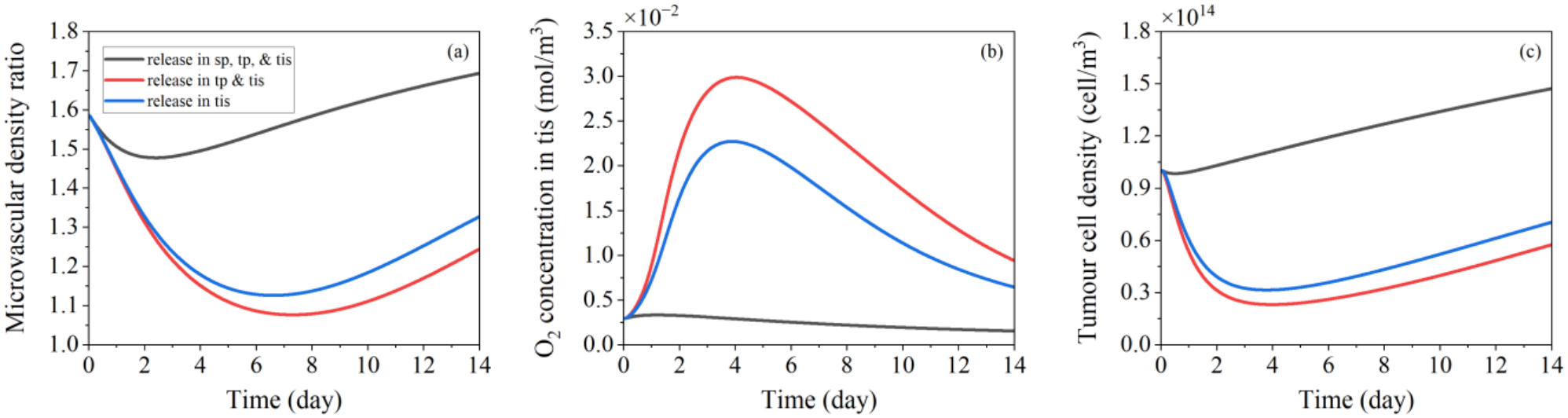
Temporal evolution of therapeutic effects under different release locations. (a) Antiangiogenic effect, (b) oxygen concentration, and (c) tumour cell density.

The oxygen dynamics in **Figure 6**(b) present a similar response to the release location. The highest oxygen concentration is observed under Scenario 2, where microvascular normalisation is most pronounced. Improved blood perfusion enhances oxygen delivery to the tumour, resulting in superior oxygenation compared with Scenario 3 and Scenario 1. Consequently, the evolution of tumour cell density also follows the same ranking, as shown in **Figure 6**(c). The greatest tumour cell killing is achieved under Scenario 2 owing to the highest intratumoural concentration of free doxorubicin, whereas Scenario 1 exhibits the weakest therapeutic response because of its substantially lower drug availability within the tumour tissue. Overall, the results demonstrate that the spatial location of drug release plays a critical role in determining drug availability, vascular remodelling, oxygen transport, and therapeutic efficacy. Among the scenarios considered, tumour-region-specific release (Scenario 2) provides the most favourable balance between drug delivery and vascular normalisation, leading to the most effective tumour control.

The delivery outcomes associated with different drug-release scenarios are further quantitatively evaluated in **Table 3**. The comparisons demonstrate that releasing the drug into both the tumour plasma and tumour tissue achieves the most favourable therapeutic outcomes, resulting in the highest peak drug concentration, the lowest minimum tumour cell density, the longest delay in tumour regrowth, and highest oxygen exposure. This is followed by drug release into the tumour tissue alone, and then by drug release into the systemic plasma, tumour plasma and tumour tissue. Moreover, although drug release into both the tumour plasma and tumour tissue results in a slightly higher systemic plasma drug exposure than release into the tumour tissue alone, it substantially reduces systemic drug exposure compared with the scenario involving drug release into all three compartments. This finding indicates that release within the tumour plasma and tissue can effectively reduce systemic toxicity and risk of adverse effects but also improve treatment efficacy.

**Table 3.** Quantitative evaluation of drug delivery under different release scenarios.

| Release scenarios | $AUC_{\mathrm{sp}}^{\mathrm{fd}}\ \left(\frac{\mathrm{mol}}{\mathrm{m}^3}\mathrm{day}\right)$ | $AUC_{\mathrm{tis}}^{\mathrm{fd}}\ \left(\frac{\mathrm{mol}}{\mathrm{m}^3}\mathrm{day}\right)$ | $C_{\mathrm{tis,max}}^{\mathrm{fd}}\ \left(\frac{\mathrm{mol}}{\mathrm{m}^3}\right)$ | $AUC_{\mathrm{tis}}^{\mathrm{oxy}}\ \left(\frac{\mathrm{mol}}{\mathrm{m}^3}\mathrm{day}\right)$ | $N_{\mathrm{min}}\ \left(\frac{\mathrm{cells}}{\mathrm{m}^3}\right)$ | *T*<sub>rgr</sub> (day) |
|---|---|---|---|---|---|---|
| in sp, tp & tis | 1.45 × 10<sup>−4</sup> | 3.23 × 10<sup>−4</sup> | 7.57 × 10<sup>−4</sup> | 3.36 × 10<sup>−2</sup> | 9.83 × 10<sup>13</sup> | 0.50 |
| in tp & tis | 6.51 × 10<sup>−8</sup> | 2.05 × 10<sup>−2</sup> | 1.08 × 10<sup>−2</sup> | 2.75 × 10<sup>−1</sup> | 2.30 × 10<sup>13</sup> | 3.96 |
| in tis | 4.66 × 10<sup>−8</sup> | 1.47 × 10<sup>−2</sup> | 7.43 × 10<sup>−3</sup> | 1.97 × 10<sup>−1</sup> | 3.14 × 10<sup>13</sup> | 3.79 |

### 3.4. Release rate

**Figure 7** illustrates the influence of the drug release rate on the performance of combination therapy. Since drug release is assumed to occur within the tumour region, namely the tumour plasma and tumour tissue, increasing the release rate progressively reduces the concentration of liposome-encapsulated drug in these two compartments. This behaviour is expected because a larger fraction of the encapsulated drug is converted into the free form over a shorter period of time. In contrast, the response of liposomal drug concentration in the systemic plasma does not follow a monotonic trend, as shown in **Figure 7**(a). Instead, a non-linear relationship is observed, with the systemic liposome concentration initially decreasing and subsequently increasing as the release rate increases. This behaviour results from the competition between two mechanisms. On the one hand, faster drug release within the tumour region reduces the amount of liposomal drug returning from the tumour plasma to the systemic circulation through blood perfusion, thereby lowering systemic liposome concentrations. On the other hand, drug exchange between the systemic plasma and tumour plasma is regulated by the tumour vascular volume, which is itself affected by the antiangiogenic effect. As vascular normalisation reduces microvascular volume, the bidirectional transport of liposomes between the two plasma compartments decreases. This reduction in inter-compartmental exchange can increase liposome retention within the systemic circulation. The interplay between these competing mechanisms gives rise to the observed non-monotonic behaviour.

**Figure 7.**
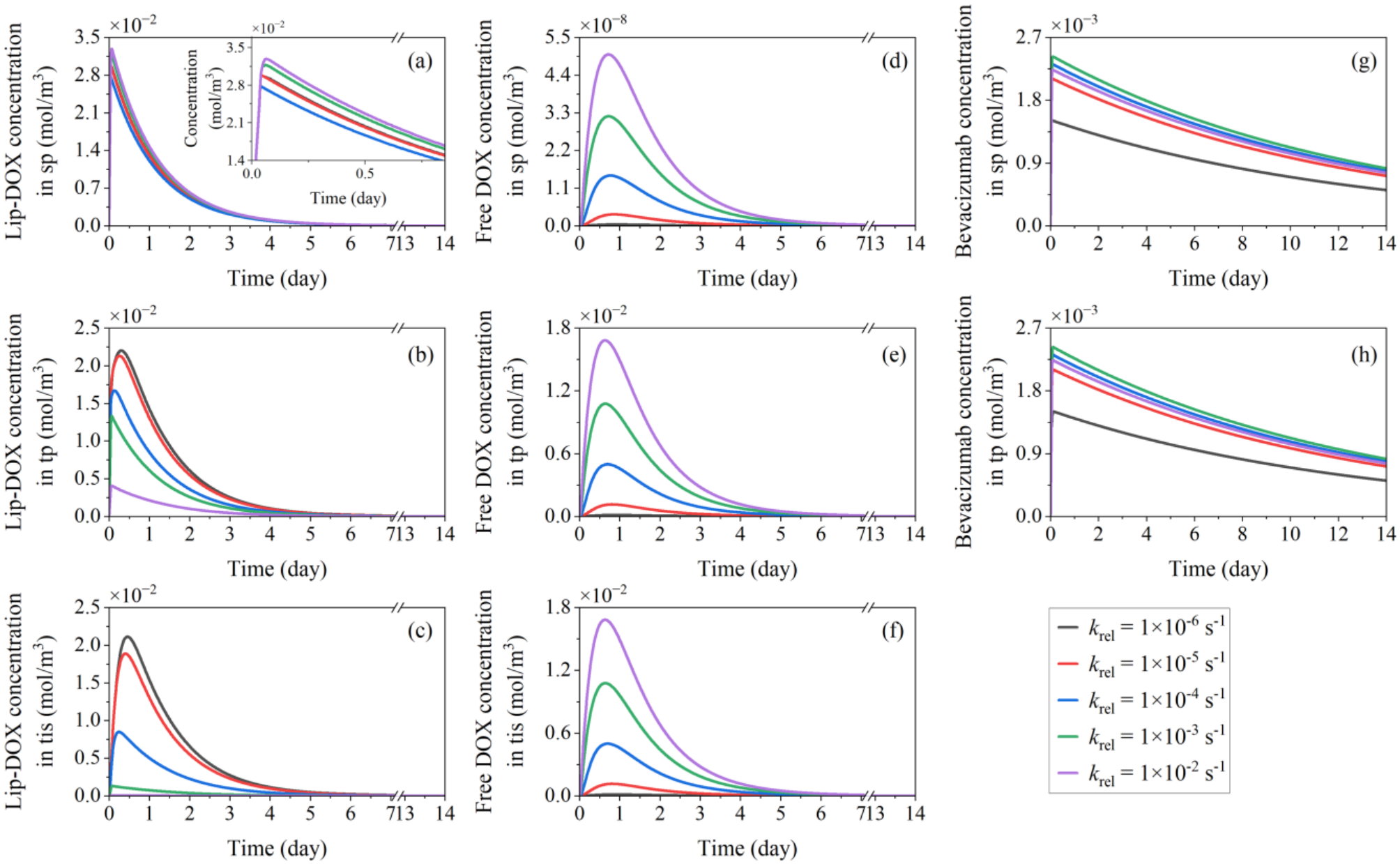
Time courses of chemotherapeutic and anti-angiogenic drug concentrations using the liposomes with different release rates. Liposomal doxorubicin concentration in the systemic plasma (a), tumour plasma (b), and tumour tissue (c); Free doxorubicin concentration in the systemic plasma (d), tumour plasma (e), and tumour tissue (f); Bevacizumab concentration in the systemic plasma (g) and tumour plasma (h).

Moreover, increasing the release rate accelerates the conversion of liposome-encapsulated drug into free doxorubicin within the tumour region. Consequently, the concentrations of free doxorubicin in both the tumour plasma and tumour tissue increase with the release rate. Because no drug release occurs within the systemic plasma, free doxorubicin present in this compartment originates entirely from transport from the tumour plasma. Therefore, the concentration of free doxorubicin in the systemic plasma exhibits a response to release rate similar to that observed in the tumour plasma.

A comparable non-linear relationship is observed for bevacizumab concentrations in the systemic plasma and tumour plasma. Similar to the liposomal drug, the accumulation of bevacizumab is governed by the competing effects of blood perfusion enhancement and vascular volume reduction induced by the antiangiogenic effect. These competing mechanisms jointly determine the distribution of bevacizumab within the different compartments.

**Figure 8** presents the corresponding therapeutic responses under different release rates. The results demonstrate that increasing the release rate enhances vascular normalisation, improves oxygen availability within the tumour tissue, and promotes tumour cell killing. Faster drug release increases the concentration of bioavailable doxorubicin within the tumour, thereby strengthening the cytotoxic effect and suppressing tumour-induced angiogenesis more effectively.

**Figure 8.**
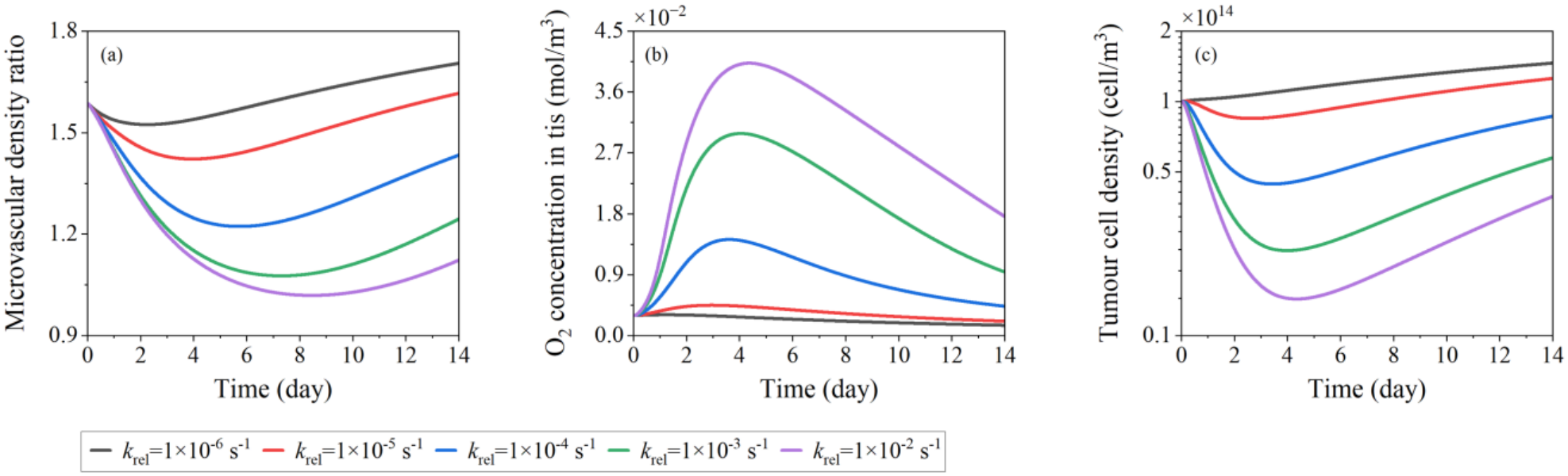
Temporal evolution of therapeutic effects using liposomes with different release rates. (a) Antiangiogenic effect, (b) oxygen concentration, and (c) tumour cell density.

The simulations further reveal the existence of a critical release-rate range below which therapeutic efficacy deteriorates substantially. When the release rate decreases to the order of *O*(10^−5^) s^−1^, only limited improvement in tumour oxygenation is achieved. As the release rate is further reduced to the order of *O*(10^−6^) s^−1^, tumour hypoxia progressively worsens, and tumour cell density continues to increase over time. This behaviour arises because an increasingly large fraction of the drug remains in the liposome-encapsulated form and is therefore unable to exert its therapeutic effect before being removed from the circulation through plasma clearance. Consequently, excessively slow-release kinetics reduce the amount of active drug delivered to the tumour and significantly compromise treatment efficacy. These findings highlight the critical importance of release kinetics in determining the therapeutic performance of liposomal drug delivery systems. While localised release improves tumour-specific drug accumulation, an excessively slow-release rate can substantially limit drug bioavailability and negate the potential benefits of targeted delivery.

**Table 4** compares the key quantitative indicators of drug delivery outcomes achieved using liposomes with different release rates. The results show that, when the payload is released into both the tumour plasma and tumour tissue, increasing the release rate effectively enhances drug exposure in both the systemic plasma and the tumour. This, in turn, leads to improved tumour cell killing, as reflected by a lower minimum tumour cell density and a longer delay in tumour regrowth, as well as greater oxygen exposure within the tumour. However, it is important to note that, compared with the slowest release rate, the fastest release rate may increase systemic drug exposure by two to three orders of magnitude, whereas the corresponding increase in tumour drug exposure is approximately two orders of magnitude. This disproportionate increase in systemic exposure may entail a greater risk of systemic toxicity and adverse effects, highlighting the need for further evaluation of the balance between therapeutic benefits and potential risks.

**Table 4.**
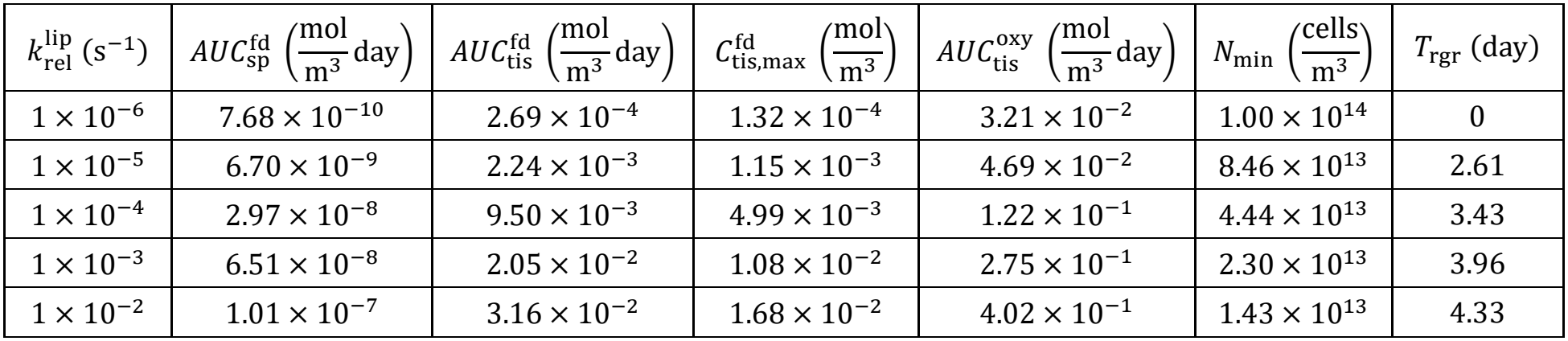
Quantitative evaluation of drug delivery using liposomes with different release rates.

| *k*<sub>rel</sub><sup>lip</sup> (s<sup>−1</sup>) | $AUC_{\text{sp}}^{\text{fd}} \left(\frac{\text{mol}}{\text{m}^3}\text{day}\right)$ | $AUC_{\text{tis}}^{\text{fd}} \left(\frac{\text{mol}}{\text{m}^3}\text{day}\right)$ | $C_{\text{tis,max}}^{\text{fd}} \left(\frac{\text{mol}}{\text{m}^3}\right)$ | $AUC_{\text{tis}}^{\text{oxy}} \left(\frac{\text{mol}}{\text{m}^3}\text{day}\right)$ | $N_{\text{min}} \left(\frac{\text{cells}}{\text{m}^3}\right)$ | *T*<sub>rgr</sub> (day) |
|---|---|---|---|---|---|---|
| 1 × 10<sup>−6</sup> | 7.68 × 10<sup>−10</sup> | 2.69 × 10<sup>−4</sup> | 1.32 × 10<sup>−4</sup> | 3.21 × 10<sup>−2</sup> | 1.00 × 10<sup>14</sup> | 0 |
| 1 × 10<sup>−5</sup> | 6.70 × 10<sup>−9</sup> | 2.24 × 10<sup>−3</sup> | 1.15 × 10<sup>−3</sup> | 4.69 × 10<sup>−2</sup> | 8.46 × 10<sup>13</sup> | 2.61 |
| 1 × 10<sup>−4</sup> | 2.97 × 10<sup>−8</sup> | 9.50 × 10<sup>−3</sup> | 4.99 × 10<sup>−3</sup> | 1.22 × 10<sup>−1</sup> | 4.44 × 10<sup>13</sup> | 3.43 |
| 1 × 10<sup>−3</sup> | 6.51 × 10<sup>−8</sup> | 2.05 × 10<sup>−2</sup> | 1.08 × 10<sup>−2</sup> | 2.75 × 10<sup>−1</sup> | 2.30 × 10<sup>13</sup> | 3.96 |
| 1 × 10<sup>−2</sup> | 1.01 × 10<sup>−7</sup> | 3.16 × 10<sup>−2</sup> | 1.68 × 10<sup>−2</sup> | 4.02 × 10<sup>−1</sup> | 1.43 × 10<sup>13</sup> | 4.33 |

### 3.5. Plasma clearance rate of liposomes

**Figure 9** illustrates the influence of the plasma clearance of liposomes on the performance of combination therapy. The simulation results demonstrate that reducing the plasma clearance rate effectively prolongs the survival of liposomes within the systemic circulation. As plasma clearance acts at the upstream stage of the entire drug delivery process, liposomal doxorubicin exhibits a consistent response across all compartments, with drug concentrations being inversely correlated with the liposomal plasma clearance rate. In particular, when the liposomal plasma clearance rate decreases to the order of *O*(10^−6^) s^−1^, the concentration of liposomal doxorubicin within the tumour tissue continues to increase even after the completion of drug administration. This behaviour occurs because liposomes remain at elevated concentrations within the plasma compartments for an extended period, thereby continuously supplying the drug to the tumour. Therefore, the concentration of free doxorubicin within the tumour region can increase to a higher peak value and decline more gradually as the plasma clearance of liposomes decreases. Since free doxorubicin in the systemic plasma originates primarily from transport from the tumour region through blood perfusion, its concentration exhibits a similar sensitivity to changes in liposomal plasma clearance. The prolonged retention of liposomes within the circulation, therefore, indirectly enhances free-drug availability in both the tumour and systemic compartments.

**Figure 9.**
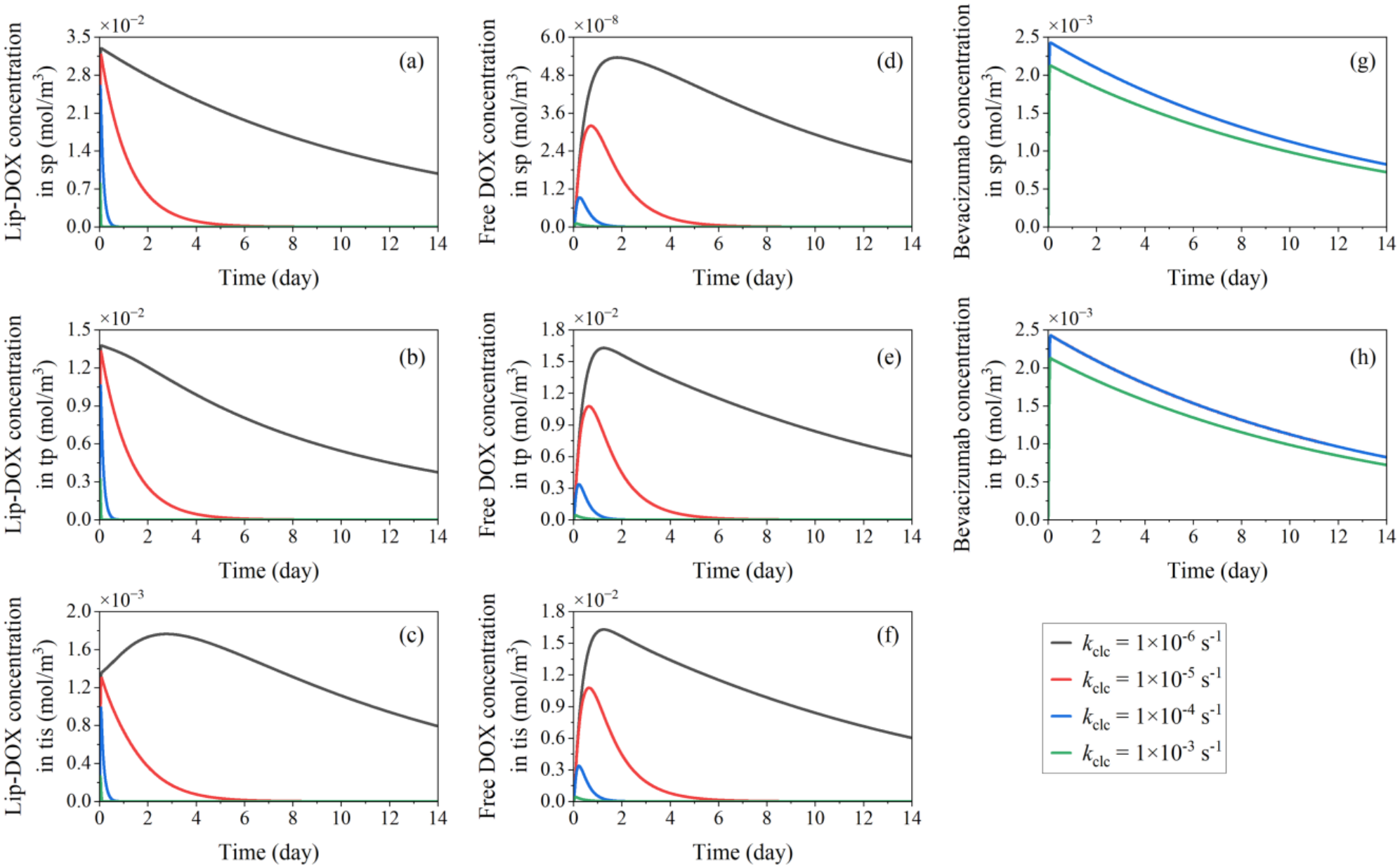
Time courses of chemotherapeutic and antiangiogenic drug concentrations using liposomes with different plasma clearance rates. Liposomal doxorubicin concentration in the systemic plasma (a), tumour plasma (b), and tumour tissue (c); Free doxorubicin concentration in the systemic plasma (d), tumour plasma (e), and tumour tissue (f); Bevacizumab concentration in the systemic plasma (g) and tumour plasma (h).

In contrast, bevacizumab concentrations in the plasma compartments show only limited sensitivity to variations in liposomal plasma clearance within the range of *O*(10^−6^) s^−1^ to *O*(10^−4^) s^−1^. Nevertheless, when liposomal plasma clearance becomes sufficiently rapid, e.g. on the order of *O*(10^−3^) s^−1^, a modest reduction in bevacizumab concentration is observed. This behaviour arises indirectly through therapy-induced changes in vascular remodelling and drug inter-compartmental transport.

**Figure 10** compares the therapeutic outcomes obtained using liposomes with different plasma clearance rates. The results demonstrate that reducing liposomal plasma clearance enhances vascular normalisation, improves oxygen availability within the tumour tissue, and enhances tumour cell killing. These improvements arise because prolonged circulation enables a larger fraction of the encapsulated drug to reach the tumour and remain available for sustained release. A particularly pronounced deterioration in treatment efficacy is observed when the liposomal plasma clearance rate reaches the order of *O*(10^−5^) s^−1^. Under this condition, only limited improvement in tumour oxygenation is achieved, and tumour cell density continues to increase throughout the treatment period. These findings indicate that the therapeutic effect becomes negligible when liposomes are removed from the circulation too rapidly. In such cases, a substantial fraction of the encapsulated cytotoxic payload is eliminated before reaching the tumour and exerting its therapeutic action. These results highlight the critical importance of prolonged systemic circulation for liposomal drug delivery. Lower plasma clearance rates not only enhance intratumoural drug accumulation but also amplify the downstream effects of vascular normalisation, oxygen transport, and tumour growth inhibition. These findings further suggest that strategies aimed at extending liposome circulation time may significantly improve the efficacy of antiangiogenic and liposomal chemotherapy combination treatments.

**Figure 10.**
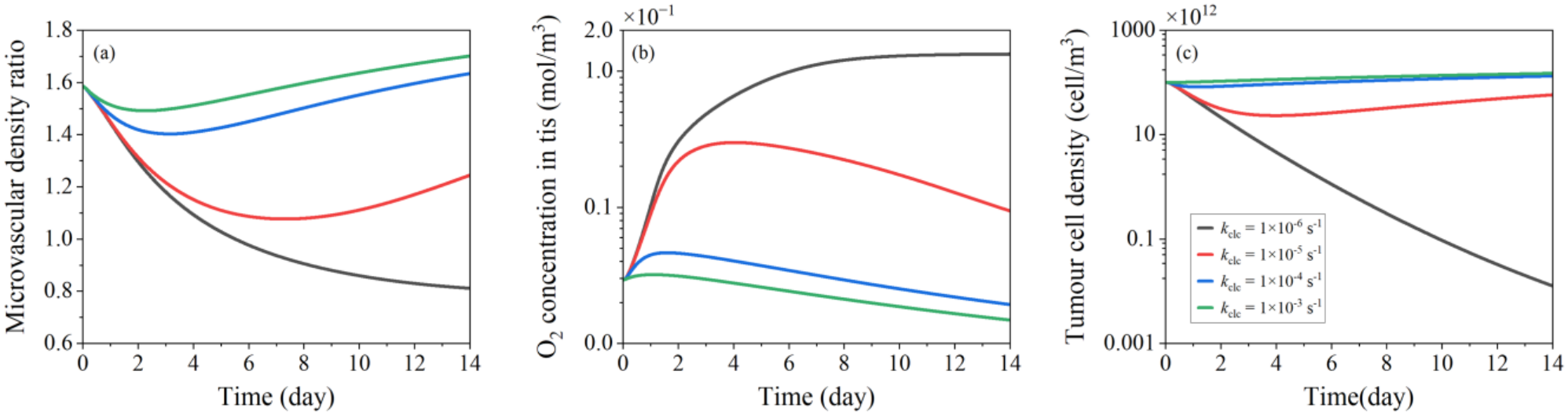
Temporal evolution of therapeutic effects using liposomes with different plasma clearance rates. (a) Antiangiogenic effect, (b) oxygen concentration, and (c) tumour cell density.

Presented in **Table 5** is the quantitative evaluation of drug delivery outcomes using liposomes with different plasma clearance rates. The comparisons demonstrate that increasing the plasma clearance rate of liposomes significantly reduces drug exposure in both the systemic plasma and the tumour, thereby compromising treatment efficacy. This is reflected in lower tumour oxygen exposure and peak drug concentration, a higher minimum tumour cell density, and earlier tumour regrowth. These effects can be attributed to the more rapid elimination of the drug from the body. Notably, at the slowest plasma clearance rate, in the order of *O*(10^−6^) s^−1^, the tumour cell density continues to decrease throughout the 14-day study period, with no tumour regrowth observed within this timeframe.

**Table 5.** Quantitative evaluation of drug delivery using liposomes with different plasma clearance rates.

| *k*<sub>clc</sub><sup>lip</sup> (s<sup>−1</sup>) | *AUC*<sub>sp</sub><sup>fd</sup> (mol/m<sup>3</sup> day) | *AUC*<sub>tis</sub><sup>fd</sup> (mol/m<sup>3</sup> day) | *C*<sub>tis,max</sub><sup>fd</sup> (mol/m<sup>3</sup>) | *AUC*<sub>tis</sub><sup>oxy</sup> (mol/m<sup>3</sup> day) | *N*<sub>min</sub> (cells/m<sup>3</sup>) | *T*<sub>rgr</sub> (day) |
|---|---|---|---|---|---|---|
| 1 × 10<sup>−6</sup> | 5.15 × 10<sup>−7</sup> | 1.49 × 10<sup>−1</sup> | 1.63 × 10<sup>−2</sup> | 1.29 × 10<sup>0</sup> | 1.27 × 10<sup>10</sup> | − |
| 1 × 10<sup>−5</sup> | 6.51 × 10<sup>−8</sup> | 2.05 × 10<sup>−2</sup> | 1.08 × 10<sup>−2</sup> | 2.75 × 10<sup>−1</sup> | 2.30 × 10<sup>13</sup> | 3.96 |
| 1 × 10<sup>−4</sup> | 5.85 × 10<sup>−9</sup> | 2.04 × 10<sup>−3</sup> | 3.37 × 10<sup>−3</sup> | 4.50 × 10<sup>−2</sup> | 8.16 × 10<sup>13</sup> | 1.16 |
| 1 × 10<sup>−3</sup> | 5.06 × 10<sup>−10</sup> | 1.81 × 10<sup>−4</sup> | 4.31 × 10<sup>−4</sup> | 3.25 × 10<sup>−2</sup> | 9.96 × 10<sup>13</sup> | 0.31 |

### 3.6. Vascular permeability of liposomes

The temporal evolution of drug concentrations for combination therapy employing liposomes with different vascular permeabilities is presented in **Figure 11**. The simulation results indicate that increasing liposomal vascular permeability has only a negligible effect on the concentration of liposomal doxorubicin in the systemic plasma. In contrast, it substantially reduces the liposomal drug concentration in the tumour plasma. This behaviour occurs because liposomes are able to cross the microvascular wall more efficiently and accumulate within the tumour tissue. Consequently, the concentration of liposomal doxorubicin in the tumour tissue is positively correlated with this vascular permeability. The increased amount of encapsulated drug available within the tumour tissue results in greater accumulation of free doxorubicin locally. Moreover, owing to the continuous transport of free doxorubicin among the systemic plasma, tumour plasma, and tumour tissue, as well as the drug elimination in the tumour tissue and clearance in the systemic plasma, free-drug concentrations in all compartments exhibit a similar positive dependence on liposomal vascular permeability. In contrast, the bevacizumab concentrations are only weakly affected by changes in liposomal vascular permeability.

**Figure 11.**
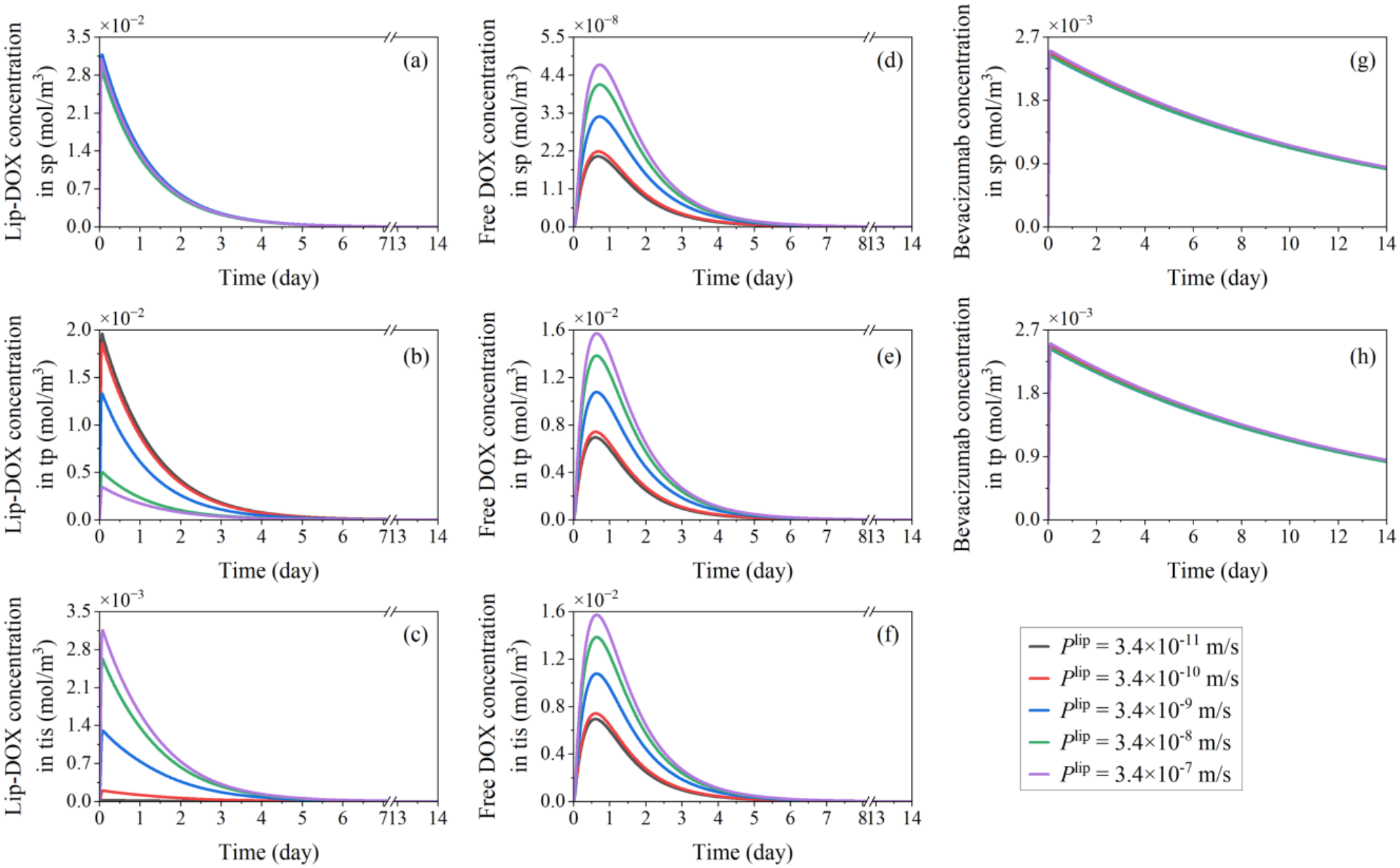
Time courses of chemotherapeutic and antiangiogenic drug concentrations using liposomes with different effective vascular permeabilities. Liposomal doxorubicin concentration in the systemic plasma (a), tumour plasma (b), and tumour tissue (c); Free doxorubicin concentration in the systemic plasma (d), tumour plasma (e), and tumour tissue (f); Bevacizumab concentration in the systemic plasma (g) and tumour plasma (h).

**Figure 12** shows the corresponding therapeutic responses. Consistent with the free drug concentration profiles, increased liposomal vascular permeability enhances vascular normalisation, improves oxygen availability within the tumour tissue, and promotes tumour cell killing. These improvements result from the increased accumulation of free doxorubicin within the tumour microenvironment, which strengthens the cytotoxic effect and further suppresses tumour-induced angiogenesis. Notably, the influence of vascular permeability on therapeutic outcome is highly non-linear. Increasing permeability from the order of *O*(10^−10^) m/s to *O*(10^−8^) m/s produces substantial improvements in drug delivery and treatment efficacy. However, further increases beyond *O*(10^−8^) m/s yield less benefit. Similarly, when permeability is below approximately *O*(10^−10^) m/s, variations in this parameter have only a relatively limited impact on treatment outcome. These results suggest the existence of a permeability-sensitive regime in which transvascular transport acts as a major limiting factor for drug delivery. Once vascular permeability becomes sufficiently high, however, other processes, including drug release kinetics, blood perfusion, vascular volume, and systemic clearance, become the dominant factors governing therapeutic efficacy. These findings indicate that enhancing liposomal vascular permeability can significantly improve tumour drug delivery and treatment response, but only up to a threshold beyond which further increases provide diminishing returns. This observation highlights the importance of balancing liposome transport properties with other pharmacokinetic and microenvironmental factors when optimising liposome-based combination therapies.

**Figure 12.**
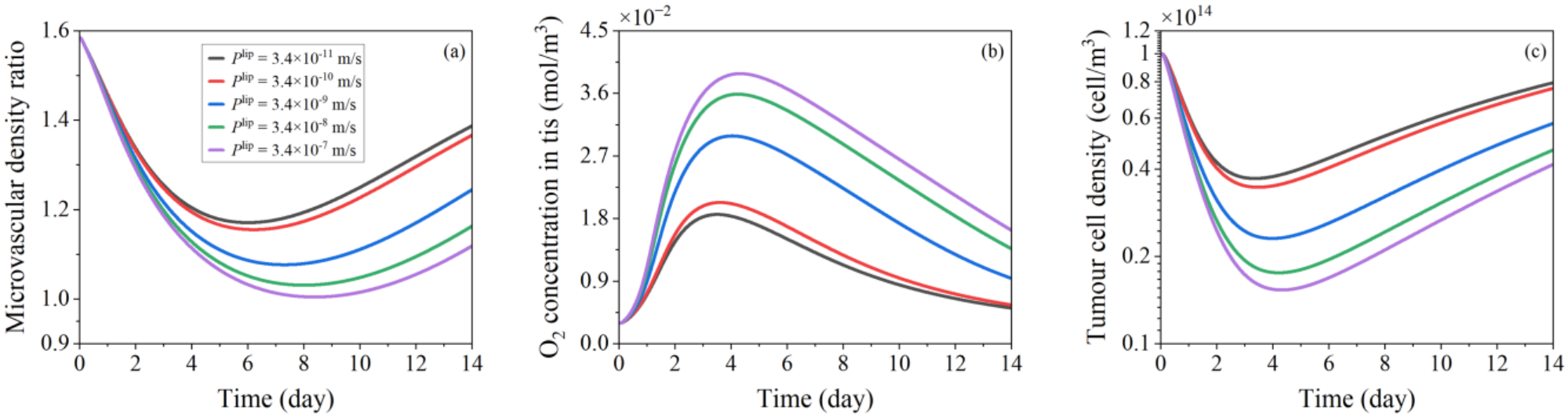
Temporal evolution of therapeutic effects using liposomes with different effective vascular permeabilities. (a) Antiangiogenic effect, (b) oxygen concentration, and (c) tumour cell density.

**Table 6** compares the drug delivery outcomes achieved using liposomes with different effective vascular permeabilities. The results show that increasing the effective vascular permeability of liposomes enhances drug exposure in both the systemic plasma and the tumour. While the former may increase the risk of adverse effects, the latter leads to higher peak drug concentrations, a lower minimum tumour cell density, and more sustained treatment efficacy. Moreover, increased vascular permeability also helps alleviate tumour hypoxia, as reflected by improved oxygen exposure within the tumour. It is also worth noting that the changes in these quantitative indicators resulting from variations in effective vascular permeability remain within the same order of magnitude. This contrasts with the effects of varying the release rate (see **Table 4**) and liposome plasma clearance rate (see **Table 5**), which can lead to changes spanning several orders of magnitude.

**Table 6.**
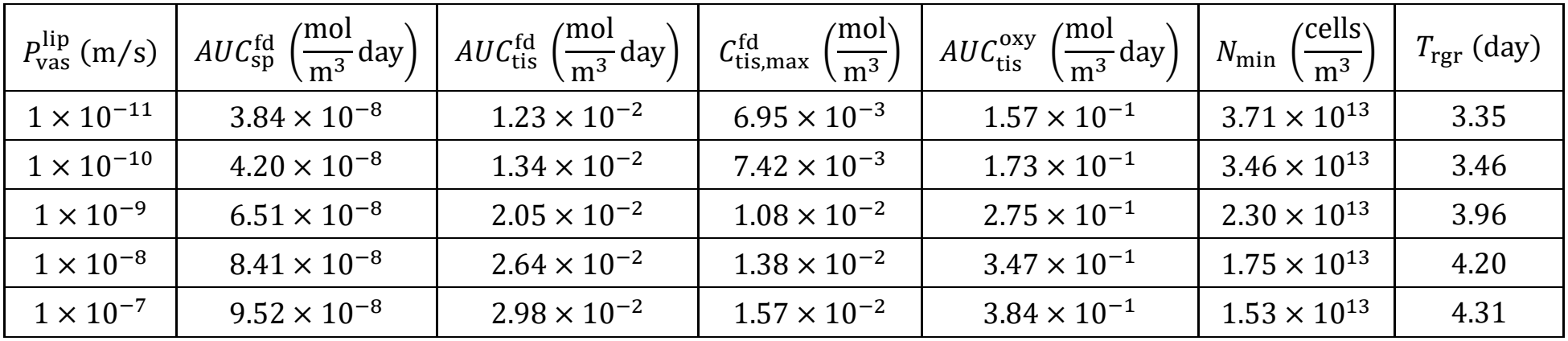
Quantitative evaluation of drug delivery using liposomes with different effective vascular permeabilities.

### 3.7. Transport sensitivity to vascular normalisation

The antiangiogenesis-related parameter *g*, which defines the extent to which vascular normalisation enhances blood perfusion and transvascular transport, is assigned a value of 3 in the preceding simulations. Although this value is consistent with experimental observations in murine studies (18) reporting the blood perfusion and transvascular transport following antiangiogenic therapy in the improving phase, the extent to which vascular normalisation influences drug transport remains an important topic of investigation. To explore this effect, the value of *g* is systematically varied. Negative values are also considered as part of an exploratory analysis. This is motivated by the existence of highly perfused tumours, in which blood flow can exceed that of the corresponding normal tissue (23). The resulting drug concentration profiles are presented in **Figure 13**.

**Figure 13.**
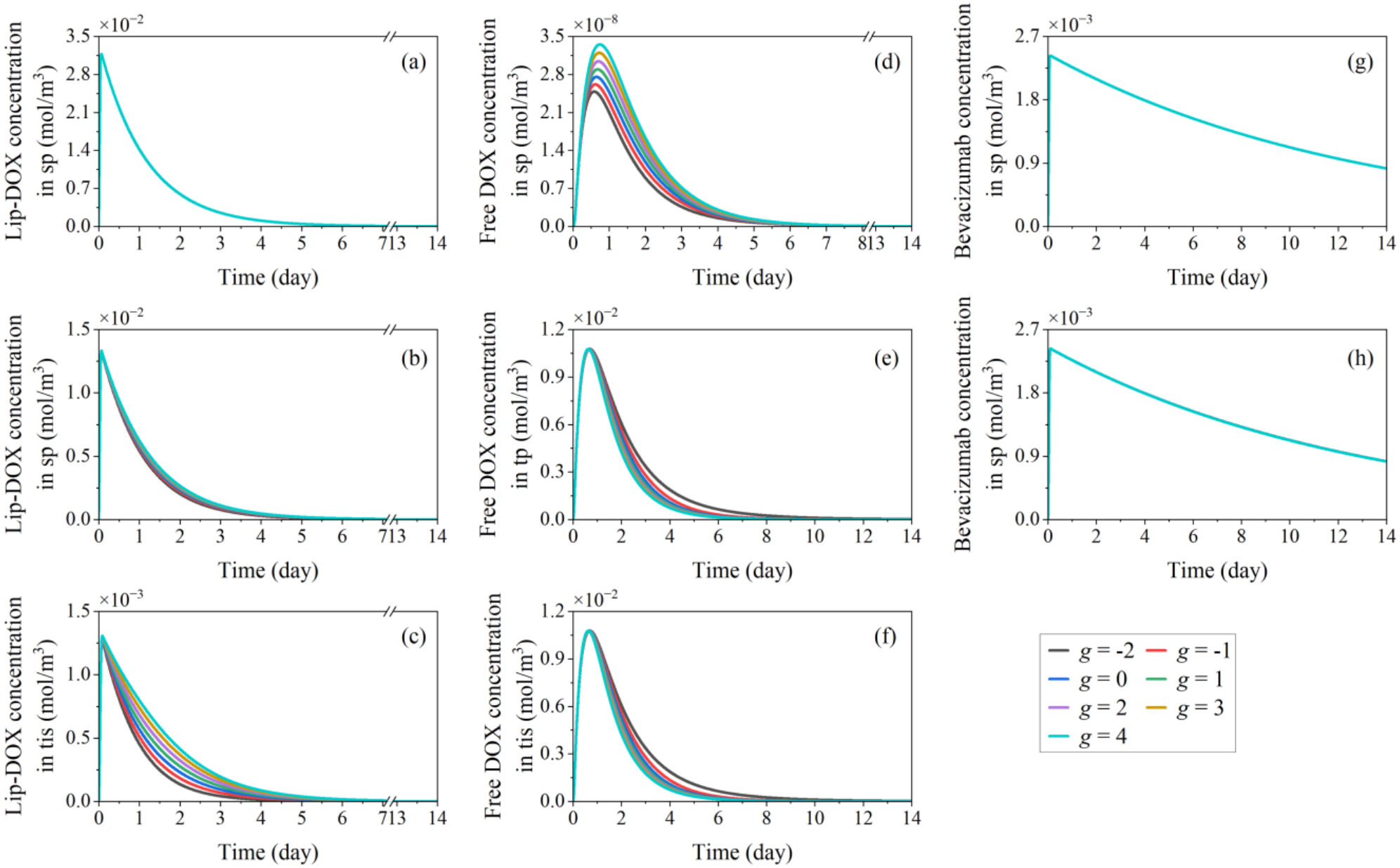
Time courses of chemotherapeutic and antiangiogenic drug concentrations when *g* is set to different values. Liposomal doxorubicin concentration in the systemic plasma (a), tumour plasma (b), and tumour tissue (c); Free doxorubicin concentration in the systemic plasma (d), tumour plasma (e), and tumour tissue (f); Bevacizumab concentration in the systemic plasma (g) and tumour plasma (h).

The results indicate that the concentration of liposomal doxorubicin in the systemic plasma is relatively insensitive to changes in *g*. In contrast, increasing *g* enhances liposome accumulation within the tumour plasma. This behaviour arises because improved blood perfusion facilitates the delivery of a greater quantity of drug from the systemic circulation into the tumour region. The enhancement becomes even more pronounced in the tumour tissue, where the combined effects of increased blood perfusion and enhanced transvascular transport promote further liposome accumulation in the tissue.

Interestingly, the concentration of free doxorubicin within the tumour region exhibits an opposite trend and decreases with increasing *g*. It should be noted that drug release occurs exclusively within the tumour region, making the tumour plasma and tumour tissue the primary sources of free doxorubicin. As the effect of vascular normalisation becomes more pronounced, both blood perfusion and transvascular transport are enhanced, accelerating the transport of free doxorubicin from the tumour region to the downstream compartment, namely the systemic plasma. As a result, free doxorubicin concentrations within the tumour region decrease, whereas concentrations within the systemic plasma increase with increasing *g*. These findings highlight the complex interplay between enhanced drug delivery and enhanced drug removal induced by vascular normalisation. In contrast, bevacizumab concentrations remain largely unaffected by variations in *g*.

The influence of the extent of vascular normalisation on therapeutic efficacy is illustrated in **Figure 14**. The results show that increasing *g* leads to a reduction in both vascular normalisation and tumour cell killing. The diminished therapeutic effect is primarily attributed to the lower concentration of free doxorubicin within the tumour region, which reduces cytotoxic activity against tumour cells. Consequently, the suppression of tumour-induced angiogenesis becomes less pronounced.

**Figure 14.**
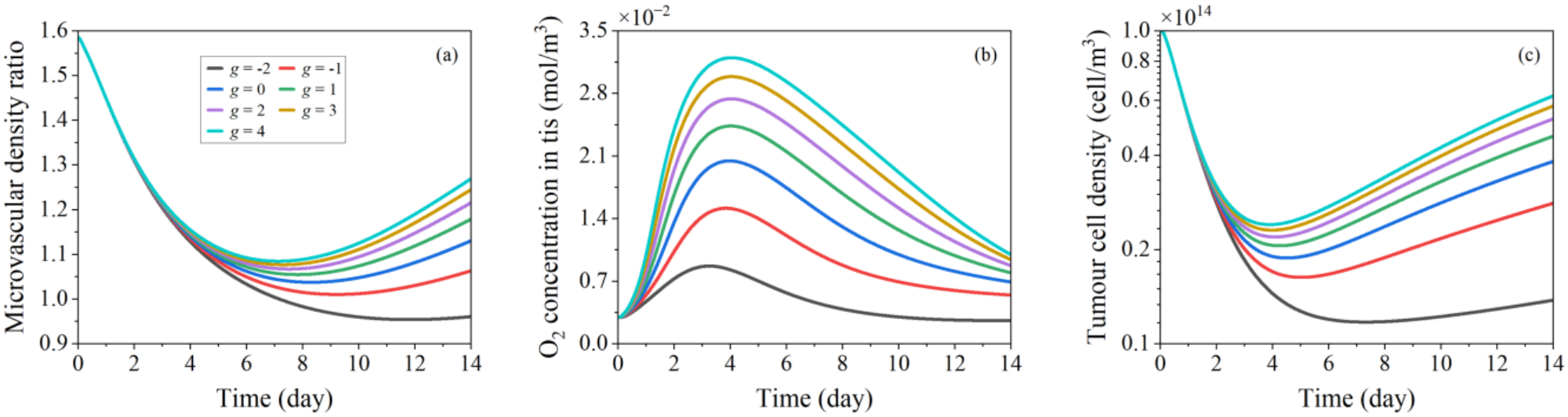
Temporal evolution of therapeutic effects when *g* is set to different values. (a) Antiangiogenic effect, (b) oxygen concentration, and (c) tumour cell density.

It is noteworthy that the evolution of microvascular density during approximately the first two hours of treatment is nearly identical for all values of *g*. As shown in **Table 1**, the administrations of both liposomal doxorubicin and bevacizumab are completed within this time window. Consequently, variations in *g* have a negligible influence on the increasing phase of drug concentrations in the systemic plasma. Only after the therapeutic effects begin to alter microvascular density do differences among the various *g* values emerge. Furthermore, once these differences in microvascular density develop, the concentrations in the tumour plasma have already been established. As a result, the corresponding changes in drug exchange by blood perfusion could be comparatively small when considered alongside other transport mechanisms governing liposomal doxorubicin and bevacizumab distribution in the systemic circulation. This may explain the observation that the concentrations of both liposomal doxorubicin and bevacizumab in the systemic plasma exhibit significantly limited sensitivity to variations in *g*.

In contrast, oxygen availability within the tumour tissue increases with increasing *g*. Enhanced vascular normalisation improves blood perfusion and facilitates oxygen transport from the systemic circulation to the tumour vasculature. The resulting increase in oxygen supply outweighs the effects of tumour growth-induced oxygen consumption, leading to improved tumour oxygenation despite the reduction in chemotherapeutic efficacy.

These findings demonstrate that vascular normalisation exerts competing influences on treatment outcome. While stronger vascular normalisation improves oxygen delivery and facilitates liposome transport into the tumour, it simultaneously accelerates the removal of released drug from the tumour microenvironment. As a result, enhanced vascular transport does not necessarily translate into increased intratumoural free-drug exposure or improved tumour control. This observation highlights the importance of balancing vascular normalisation and local drug retention when optimising antiangiogenic and liposomal chemotherapy combination therapies.

**Table 7** compares the drug delivery outcomes under different values of *g*, which characterises the extent to which vascular normalisation alters transvascular transport and blood perfusion. The results show that increasing *g* enhances oxygen exposure in the tumour tissue and drug exposure in the systemic plasma but reduces drug exposure within the tumour. In contrast, the peak tumour drug concentration remains relatively insensitive to changes in *g*. This altered drug distribution leads to a higher minimum tumour cell density and earlier tumour regrowth, indicating reduced treatment efficacy.

**Table 7.**
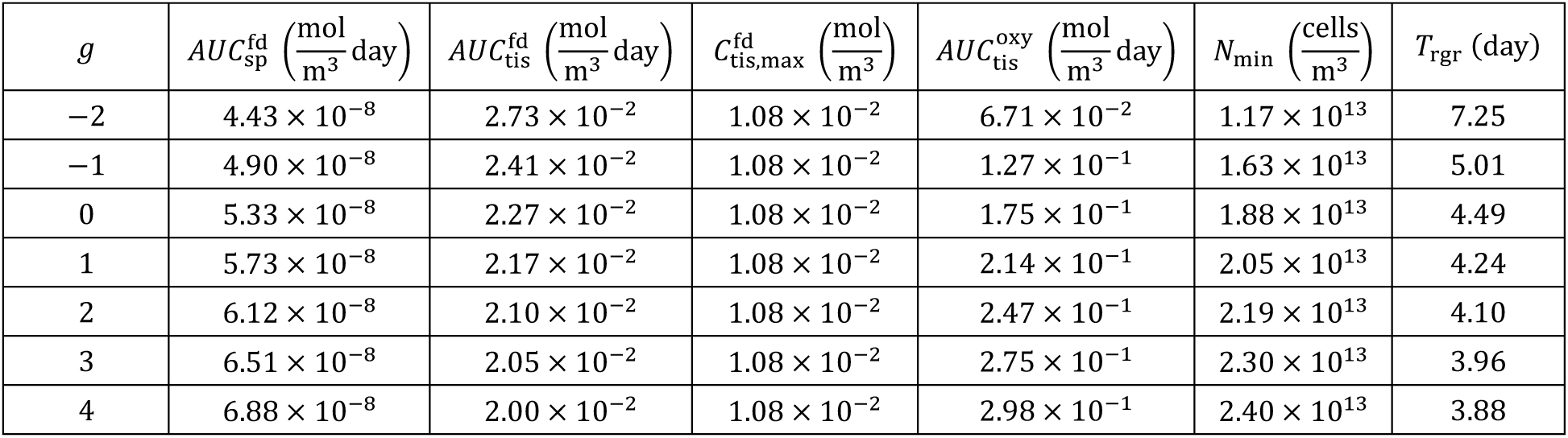
Quantitative evaluation of drug delivery when *g* is set to different values.

| *g* | $AUC_{\text{sp}}^{\text{fd}} \left(\frac{\text{mol}}{\text{m}^3}\text{day}\right)$ | $AUC_{\text{tis}}^{\text{fd}} \left(\frac{\text{mol}}{\text{m}^3}\text{day}\right)$ | $C_{\text{tis,max}}^{\text{fd}} \left(\frac{\text{mol}}{\text{m}^3}\right)$ | $AUC_{\text{tis}}^{\text{oxy}} \left(\frac{\text{mol}}{\text{m}^3}\text{day}\right)$ | $N_{\text{min}} \left(\frac{\text{cells}}{\text{m}^3}\right)$ | *T*<sub>rgr</sub> (day) |
|---|---|---|---|---|---|---|
| −2 | 4.43 × 10<sup>−8</sup> | 2.73 × 10<sup>−2</sup> | 1.08 × 10<sup>−2</sup> | 6.71 × 10<sup>−2</sup> | 1.17 × 10<sup>13</sup> | 7.25 |
| −1 | 4.90 × 10<sup>−8</sup> | 2.41 × 10<sup>−2</sup> | 1.08 × 10<sup>−2</sup> | 1.27 × 10<sup>−1</sup> | 1.63 × 10<sup>13</sup> | 5.01 |
| 0 | 5.33 × 10<sup>−8</sup> | 2.27 × 10<sup>−2</sup> | 1.08 × 10<sup>−2</sup> | 1.75 × 10<sup>−1</sup> | 1.88 × 10<sup>13</sup> | 4.49 |
| 1 | 5.73 × 10<sup>−8</sup> | 2.17 × 10<sup>−2</sup> | 1.08 × 10<sup>−2</sup> | 2.14 × 10<sup>−1</sup> | 2.05 × 10<sup>13</sup> | 4.24 |
| 2 | 6.12 × 10<sup>−8</sup> | 2.10 × 10<sup>−2</sup> | 1.08 × 10<sup>−2</sup> | 2.47 × 10<sup>−1</sup> | 2.19 × 10<sup>13</sup> | 4.10 |
| 3 | 6.51 × 10<sup>−8</sup> | 2.05 × 10<sup>−2</sup> | 1.08 × 10<sup>−2</sup> | 2.75 × 10<sup>−1</sup> | 2.30 × 10<sup>13</sup> | 3.96 |
| 4 | 6.88 × 10<sup>−8</sup> | 2.00 × 10<sup>−2</sup> | 1.08 × 10<sup>−2</sup> | 2.98 × 10<sup>−1</sup> | 2.40 × 10<sup>13</sup> | 3.88 |

## 4. Discussion

### 4.1. Implications of the results

The simulation results demonstrate that combination therapy improves both tumour oxygenation and tumour cell killing compared with either antiangiogenic therapy or liposomal chemotherapy alone. These findings suggest the existence of synergistic interactions between the two treatment modalities. Importantly, this synergy is not merely the result of additive therapeutic effects but arises from amplified gains generated through the interactions between vascular remodelling, oxygen transport, and drug delivery. Furthermore, the simulations indicate that the chemotherapy-induced reduction in tumour cell population can attenuate tumour cell-driven angiogenesis. Under the continued influence of intrinsic vascular regression, the diminished angiogenic stimulus results in a progressive reduction in microvascular density in the tumour. This mechanism acts in the same direction as antiangiogenic therapy, which directly inhibits vascular growth. Together, these complementary effects contribute to the normalisation of the tumour vasculature and enhance the overall therapeutic efficacy of the combination treatment.

At the same time, it should be recognised that competing mechanisms also exist within the therapeutic system. In particular, vascular normalisation increases oxygen availability within the tumour and alleviates hypoxia. While improved oxygenation enhances the physiological state of the tumour microenvironment, the resulting increase in oxygen concentration can also accelerate tumour cell proliferation, thereby partially offsetting the cytotoxic effects of chemotherapy. In addition, the enhancement of drug transport induced by vascular normalisation gradually diminishes over time as drug concentrations decrease and the intrinsic proliferation of tumour cells and regrowth of the vasculature become increasingly dominant. Consequently, the transport-promoting effect of vascular normalisation exhibits a time-asymmetric transient profile, characterised by a rapid onset and a gradual decay. These observations highlight the importance of treatment scheduling. Factors such as the sequence of administration, the interval between antiangiogenic and chemotherapeutic agents, and the administration duration of each treatment may substantially influence therapeutic outcomes. In the present study, both agents are infused simultaneously. Optimisation of treatment scheduling, therefore, represents an important direction for future investigation.

Another important competing mechanism arises from the interplay between the increased blood perfusion rate and the reduced tumour vascular volume, resulting from vascular normalisation. When the drug concentration in the systemic plasma exceeds that in the tumour plasma, as occurs following intravenous administration, enhanced blood perfusion has the potential to increase drug exchange between the two compartments and thereby promote drug delivery to the tumour region. However, the amount of drug transported remains constrained by the reduced tumour vascular volume under the principle of mass conservation. In contrast, when the drug concentration in the systemic plasma is lower than that in the tumour plasma, such as when free drug is released selectively within the tumour region, enhanced blood perfusion may accelerate drug washout from the therapeutic site. Consequently, the overall impact of vascular normalisation on treatment efficacy depends not only on the extent of transport enhancement but also on the spatial distribution of the drug among compartments. These findings highlight the importance of considering drug distribution dynamics and exploiting the evolving tumour microenvironment during vascular normalisation to maximise the therapeutic efficacy of chemotherapy. It is also suggested that successful integration of antiangiogenic therapy and liposomal chemotherapy requires not only enhancement of transport processes but also careful coordination between drug distribution kinetics and the temporal evolution of vascular normalisation. Furthermore, the combination therapy shown in **Figure 4** outperforms chemotherapy alone; however, the additional therapeutic benefit is relatively limited. The results indicate substantial scope for further optimisation. Future therapeutic strategies need to exploit the synergistic interactions between underlying delivery mechanisms more effectively while minimising their competition, thereby achieving greater treatment efficacy.

The present results further indicate that therapeutic efficacy can be substantially enhanced when the liposomal payload is released exclusively within the tumour region. Such a release strategy can be achieved through the use of specialised liposomal formulations and externally controlled drug-delivery approaches. For example, well-designed thermosensitive liposomes release their payload only when the surrounding temperature exceeds the phase-transition threshold of the liposomal membrane (47,48). Localised heating can be actively generated using high-intensity focused ultrasound, which increases the temperature of both the tumour plasma and tumour tissue following ultrasound energy absorption (49,50). Alternatively, restricting drug release to the tumour tissue after liposome extravasation represents another effective, although somewhat less potent, strategy. This may potentially be achieved using pH-sensitive liposomes, which exploit the relatively acidic tumour microenvironment to trigger drug release (51,52). However, it should be noted that alleviation of tumour hypoxia may attenuate the acidic tumour microenvironment by reducing glycolytic metabolism and enhancing the clearance of acidic metabolites through improved blood perfusion (53,54). Consequently, the performance of such passive controlled drug-delivery systems is likely to depend strongly on tumour metabolism, cell-cycle dynamics, and the evolving tumour microenvironment. Understanding these interactions may therefore be critical for the design and optimisation of stimuli-responsive liposomal formulations.

Focusing on tumour-region drug release, the present results demonstrate that increasing the drug-release rate and reducing liposomal plasma clearance both improve therapeutic efficacy. The efficacy of combination therapy is jointly governed by the balance between liposomal retention and payload release. Excessively rapid plasma clearance eliminates the drug carrier before effective tumour accumulation can occur, whereas excessively slow drug release prevents timely payload availability within the tumour microenvironment. Engineering liposomes with higher vascular permeability also improves therapeutic outcome by enhancing tumour accumulation and intratumoural drug delivery. However, the resulting benefit is not linearly proportional to permeability. Instead, a distinct high-sensitivity regime is observed, within which relatively small increases in permeability produce substantial therapeutic gains. Beyond this regime, further increases in vascular permeability provide only marginal improvements. These findings suggest that optimisation of liposomal transport properties should focus on identifying favourable design windows rather than simply maximising individual transport parameters.

### 4.2. Comparison with experiments

The present model describes the principal processes involved in the combination of antiangiogenic therapy and liposomal chemotherapy. Mathematical descriptions of drug and oxygen transport are formulated using compartmental models based on the principle of mass conservation, following previous studies (12,13) and (16), respectively. The models governing microvascular density under antiangiogenic effects and tumour cell density under the combined effects of proliferation and cytotoxic therapy are adopted from previous studies (8,19).

The model predictions capture several key phenomena reported in the literature, although the extent of experimental support varies among the model components. The predicted liposome concentrations in the systemic plasma are compared with experimental measurements in **Figure 15**, using model parameters and experimental data obtained from the literature (55). This comparison provides direct experimental validation of the pharmacokinetic model for liposomal transport. The influence of antiangiogenic therapy on drug transport exhibits a time-asymmetric transient behaviour, characterised by a rapid increase followed by a gradual decline. Following the initiation of antiangiogenic treatment, transvascular drug transport increases, reaches a maximum, and subsequently declines over time. This predicted trend is consistent with observations from animal studies (18), which also provide the experimental basis for parameterising the antiangiogenesis model. In addition, the simulations predict an increase in tumour oxygen concentration during combination therapy. The resulting reduction in hypoxia promotes tumour cell proliferation. Consequently, tumour cell killing is determined by the competition between two opposing mechanisms: enhanced tumour proliferation induced by improved oxygenation and increased cytotoxicity resulting from chemotherapeutic drug exposure. These predicted responses are qualitatively consistent with findings reported in the literature (56,57). It should be noted that, apart from the direct experimental comparison of liposomal pharmacokinetics shown in **Figure 15**, the other results presented here represent model-based predictions. Their consistency with previously reported experimental observations provides qualitative support for the model predictions but does not constitute direct experimental validation of these predictions.

**Figure 15.**
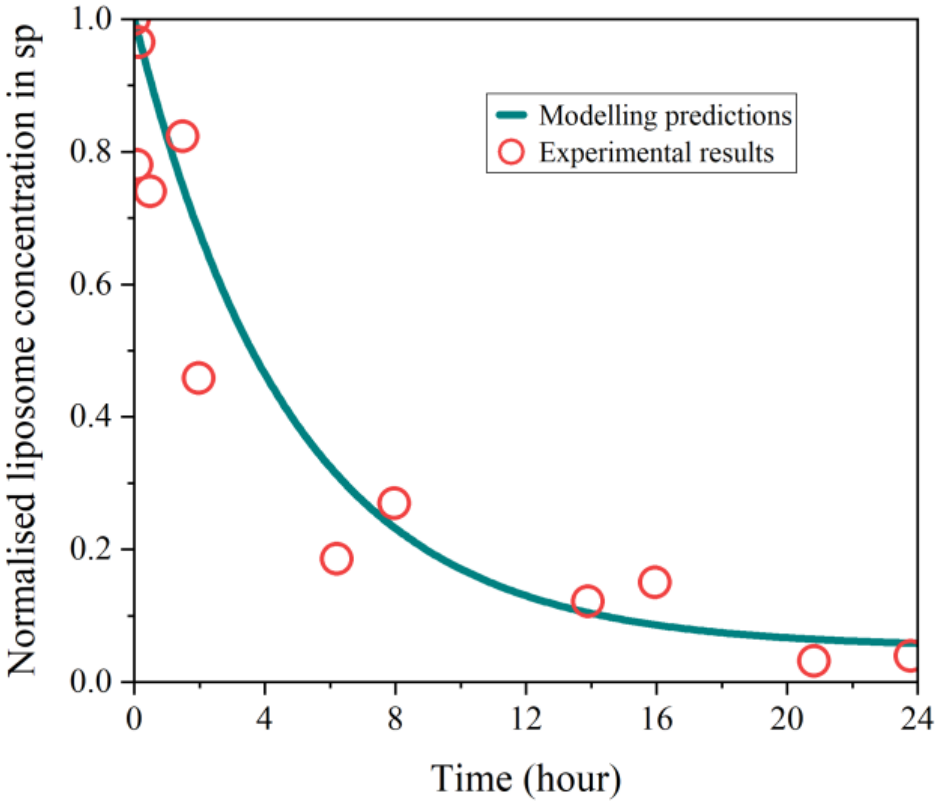
Comparison between modelling and experimental results. The model parameters and experimental data are extracted from the reported study (55).

Nevertheless, it should be emphasised that the present model provides primarily qualitative rather than quantitative predictions. On the one hand, although all model parameters are obtained from published studies, as shown in **Table 1**, these values originate from diverse experimental sources, including different species and experimental conditions. Consequently, the selected parameter values are representative of the underlying physiological processes but may not accurately reflect any specific tumour type, animal model, or patient population. On the other hand, while the model incorporates the major transport and therapeutic processes, several secondary mechanisms are either simplified or represented through lumped formulations. These assumptions and limitations, together with potential approaches for addressing them, are discussed below.

### 4.3. Assumptions and limitations

In the present model, the effect of vascular normalisation on drug transport is assumed to be linearly related to the extent of vascular normalisation and is governed by the parameter *g*, as specified in **Equation (17)**. This mathematical formulation can successfully reproduce the enhancement of transvascular drug transport following the initiation of antiangiogenic therapy, as well as the gradual attenuation of this enhancement over time. However, it should be recognised that the influence of vascular normalisation on transvascular transport arises from multiple underlying mechanisms.

The transvascular transport rate of therapeutic agents, *J*, is commonly expressed as (17)

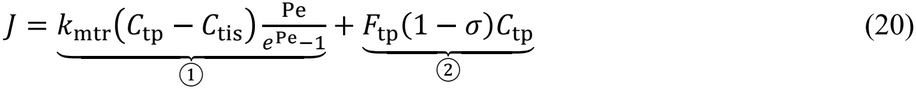

where term ① represents transport across the endothelial cells of the capillary wall, whereas term ② describes convective transport associated with plasma leakage from the capillary lumen into the tumour tissue. *F*_tp_ denotes the plasma leakage rate from the microvasculature to the tumour tissue. In practice, it is often difficult to isolate the contributions of these two transport mechanisms experimentally. As a result, the measured effective transvascular mass transfer rate, *k*_mtr_, generally reflects the combined effects of both processes. The Péclet number is therefore introduced to correct the term ① by accounting for convective contributions to transvascular transport, defined as Pe = *F*_tp_(1 − *σ*)⁄*k*_mtr_, where *σ* is the drug reflection coefficient.

During combination therapy, reductions in microvascular density decrease the microvascular density, thereby influencing the mass transfer coefficient across the vessel wall, 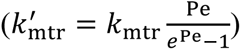 in term ① and plasma leakage, *F*_tp_, in term ②. However, the magnitude of *F*_tp_, which can be described by Starling’s law, is also governed by the pressure difference across the vessel wall and osmotic pressures. Owing to vascular normalisation, blood pressure in the microvasculature lumen can be altered. Antiangiogenic therapy is generally believed to reduce tissue pressure (56), while changes in cell density and cellular activity may also modify the interstitial osmotic pressure. Nevertheless, accurately quantifying the evolution of pressure difference across the microvasculature wall, as well as their coupled relationships with blood perfusion during vascular normalisation, remains challenging. This difficulty is further compounded by the lack of mechanistic models describing the behaviour of interstitial osmotic pressure during antiangiogenic therapy.

For these reasons, the present study employs the effective transvascular transfer rate, *k*_mtr_, to account for the combined contributions of terms ① and ② of **Equation (20)** and introduces the correction factor *f* to represent vascular-normalisation-induced changes in transvascular transport. This formulation successfully captures the enhancement of drug and oxygen transport between compartments induced by vascular normalisation. It also reproduces the gradual attenuation of this enhancement as the vasculature regrows, as well as the subsequent decline in inter-compartmental transport when microvascular density exceeds its initial level. This constitutes a simplified, lumped formulation. Future studies can incorporate additional physiological measurements to establish more mechanistic descriptions of blood perfusion, vascular pressure, and interstitial osmotic pressure during combination therapy, thereby improving predictive accuracy.

The transvascular transport of albumin-bound doxorubicin is neglected. This assumption is justified by the fact that the binding and unbinding kinetics of doxorubicin with albumin are five orders of magnitude faster than transvascular transport. Consequently, albumin-bound doxorubicin rapidly reaches a local dynamic equilibrium within each compartment, with its concentration remaining approximately three times that of free doxorubicin. A more comprehensive treatment of free and protein-bound drug transport has been presented in our previous work (26,58).

The vascular normalisation model considers intrinsic vascular growth and regression, tumour-induced angiogenesis, and the effects of antiangiogenic therapy (8). These mechanisms are directly linked to the microvascular density variable *m*. However, vascular growth and regression are regulated by a wide range of signalling molecules, including pro-angiogenic growth factors and endogenous angiogenic inhibitors (59). Incorporating these regulatory pathways into future models may further enhance predictive capability. Moreover, tumour cells may enter a dormant state under hypoxic conditions (60). Whereas the therapeutic efficacy of doxorubicin is strongly dependent on cell-cycle dynamics (61). Explicit consideration of tumour-cell dormancy and cell-cycle progression may therefore improve the accuracy of treatment-response predictions.

The present framework is based on a compartmental modelling approach. This enables rapid prediction of the total drug amount and spatially averaged concentration within each compartment. However, many solid tumours exhibit substantial spatial heterogeneity in both tissue properties and microenvironmental conditions. Future work may therefore extend the model to predict the spatiotemporal distributions of drugs, oxygen, and tumour cells. Furthermore, tumour-specific heterogeneity can increasingly be characterised using medical imaging techniques (62). Integrating imaging-derived parameters into the modelling framework may ultimately enable patient-specific simulations and support the optimisation of personalised treatment strategies.

Finally, it should be acknowledged that the present study is based on mathematical modelling. In future studies, the model should be further validated through experimental investigations and extended to incorporate additional physiological processes, particularly tissue-specific drug transport and chemotherapy-induced toxicity in healthy tissues, to provide a more comprehensive assessment of therapeutic selectivity.

## 5. Conclusions

The combination of antiangiogenic therapy and liposomal chemotherapy is numerically simulated using a mechanistic compartmental model. The results show superior performance of the combination therapy in improving both tumour oxygenation and tumour-cell killing compared with either treatment alone. The enhanced therapeutic effect is not simply additive but arises from a synergistic interaction between the two monotherapies. In particular, vascular normalisation results from the joint effects of antiangiogenic drug-induced vascular reduction, tumour cell-induced angiogenesis, and intrinsic vascular regression. This process transiently enhances blood perfusion and transvascular transport, thereby improving the delivery of oxygen and chemotherapeutic agents to the tumour. Moreover, the model also reveals competing mechanisms. Although increased blood flow promotes drug delivery to the tumour region, the concurrent reduction in tumour vascular volume limits the total amount of drug that can be exchanged. In addition, while improved oxygenation alleviates hypoxia, it simultaneously promotes tumour-cell proliferation, partially offsetting the cytotoxic effects of chemotherapy. Consequently, therapeutic outcome is governed by the dynamic balance between enhanced drug delivery and accelerated tumour growth. The simulations further indicate that therapeutic efficacy can be substantially improved when drug release is localised within the tumour region, including the tumour plasma and tissue; whereas the release only in tumour tissue yields less effective cell-killing. Under this delivery strategy, increasing the drug-release rate, reducing liposomal plasma clearance, and enhancing vascular permeability all improve treatment efficacy. However, the relationship between these transport parameters and therapeutic efficacy is not linear. Instead, the most effective performance among the tested scenarios is achieved within specific parameter ranges, suggesting that therapeutic efficacy is determined by a balance between liposomal retention, tumour accumulation, and payload release rather than by maximising any individual transport property. Overall, this study provides mechanistic insights into the interplay between vascular normalisation and liposomal drug delivery and identifies key transport processes governing therapeutic response. These findings may facilitate the rational design and optimisation of drug-delivery strategies for antiangiogenic and liposomal chemotherapy combination treatments.

## Data Availability

All data produced in the present study are available upon reasonable request to the authors

## Conflicts of interest

There are no conflicts to declare.

## Funding declaration

The authors declare that no funds, grants, or other support were received during the preparation of this manuscript.

## Author contributions

Gavin Scott: Methodology, Formal analysis, Investigation, Writing - Original Draft, Visualisation Wenbo Zhan: Conceptualisation, Investigation, Writing - Review & Editing

## Notes

### Competing Interest Statement

The authors have declared no competing interest.

